# Tabular Foundation Model versus Conventional Machine Learning for Predicting Acute Kidney Injury after Myocardial Infarction across Training-Set Sizes: A Multicohort and Simulation Study

**DOI:** 10.64898/2026.12.29.26371718

**Authors:** Noa Zeiß, David Füller, Wajima Safi, Benjamin Sasko, Oliver Ritter, Daniel Patschan, Benedikt Marahrens

## Abstract

**Aims:** Acute kidney injury (AKI) after myocardial infarction (MI) is common, but local cohorts are often too small for reliable machine-learning models. We tested whether the tabular foundation model TabPFN, which predicts without dataset-specific weight fitting or hyperparameter tuning, discriminates better than conventional methods across training-set sizes.

**Methods and results:** We compared TabPFN with penalised logistic regression, random forest and XGBoost in 293 hospital patients with MI (72 AKI events; 39 admission variables), in 12,859 patients with MI from four intensive care databases (3,042 AKI events; ten predictors from the first 24 hours), with training sets of 100– 9,577 patients, external and leave-one-database-out validation, and two simulations. TabPFN discriminated best in every main real-data analysis: AUC 0.718 vs ≤0.700 on the evaluation set (P = 0.003) and 0.777 vs ≤0.744 at an external hospital (P = 0.003), with a consistent gain of +0.019 to +0.024 over the best comparator with 250–5,000 training patients. TabPFN also had the highest precision–recall AUC and the lowest Brier score in both test sets. In the hospital cohort, TabPFN again performed best (AUC 0.79 vs 0.75–0.77; not significant). In simulations, penalised logistic regression performed similarly.

**Conclusion:** TabPFN predicted AKI after MI better than conventional models in both discrimination and overall accuracy and is a promising choice for local prediction models; penalised logistic regression is a licence-free alternative. Prospective studies are needed to establish whether TabPFN improves the early recognition and care of patients at risk.

## Introduction

Acute kidney injury (AKI) affects about one in five patients with acute myocardial infarction (MI) and up to half of those treated in intensive care units (ICUs).^1–3^ Haemodynamic compromise, venous congestion, iodinated contrast and peri-procedural complications converge in this population. AKI after MI is associated with higher in-hospital and long-term mortality, progression to chronic kidney disease and recurrent cardiovascular events.^2,4–6^ Early identification of patients at high risk could guide kidney-protective care, such as careful fluid and contrast management, avoidance of nephrotoxic drugs and closer creatinine monitoring.

Risk scores for contrast-associated AKI after percutaneous coronary intervention are established,^7,8^ and machine-learning models trained on electronic health records have been proposed for AKI after MI, often with data from the same open ICU databases.^9–12^ Most were developed and tested in a single health system, and flexible machine learning has not shown a general advantage over logistic regression for clinical prediction.^13^ A particular obstacle for individual hospitals is sample size: a reliable model requires many outcome events,^14^ whereas local cohorts of patients with MI often comprise a few hundred patients and a few dozen AKI events. Hyperparameter tuning of tree ensembles is itself unstable in such data.

TabPFN is a tabular foundation model: a transformer pre-trained on millions of synthetic datasets that predicts a new dataset by in-context learning, using the training data as context, without dataset-specific weight fitting or hyperparameter tuning.^15^ In benchmarks it outperformed tuned gradient-boosted trees on datasets of up to 10,000 samples, and its current version TabPFN-2.5 extends this range.^15,16^ Tabular foundation models are a new class of prediction methods, and TabPFN has not yet been tested thoroughly on clinical data. First clinical applications, including AKI prediction from admission data,^17^ are promising but have rarely compared TabPFN with fairly specified comparators on identical data, across training-set sizes and in external hospitals.

We therefore compared TabPFN with penalised logistic regression, random forest and XGBoost for predicting AKI after MI in three complementary settings: our own hospital cohort with detailed admission data, patients with MI from four openly available ICU databases with training sets from 100 to more than 9,500 patients and external validation, and simulations with known true risk in which training-set size, AKI prevalence and the structure of the risk model were varied. We hypothesized that TabPFN would discriminate better than conventional models and that its advantage would be largest with small training sets.

## Methods

### Study design and reporting

This retrospective prognostic modelling study combined two real-world cohorts with semi-synthetic simulations (Figure 1). Reporting follows the TRIPOD+AI statement^18^ and the CODE-EHR minimum standards for research with structured health records^19^ (checklists in the Supplementary material); risk of bias was considered with the PROBAST+AI domains.^20^ No protocol was prepared or registered, there was no patient or public involvement, and no formal sample size calculation was performed: all eligible patients were included. All analyses ran on one local workstation with an 8-GB consumer graphics processing unit (NVIDIA GeForce RTX 5060 Laptop GPU); no patient data were sent to external services. The use of Cohort A data was approved by the ethics committee of the State of Brandenburg (approval 2026-16-BO-ff, 15 May 2026). The ICU databases are de-identified and were accessed after PhysioNet credentialing under the respective data use agreements.

**Figure 1.**
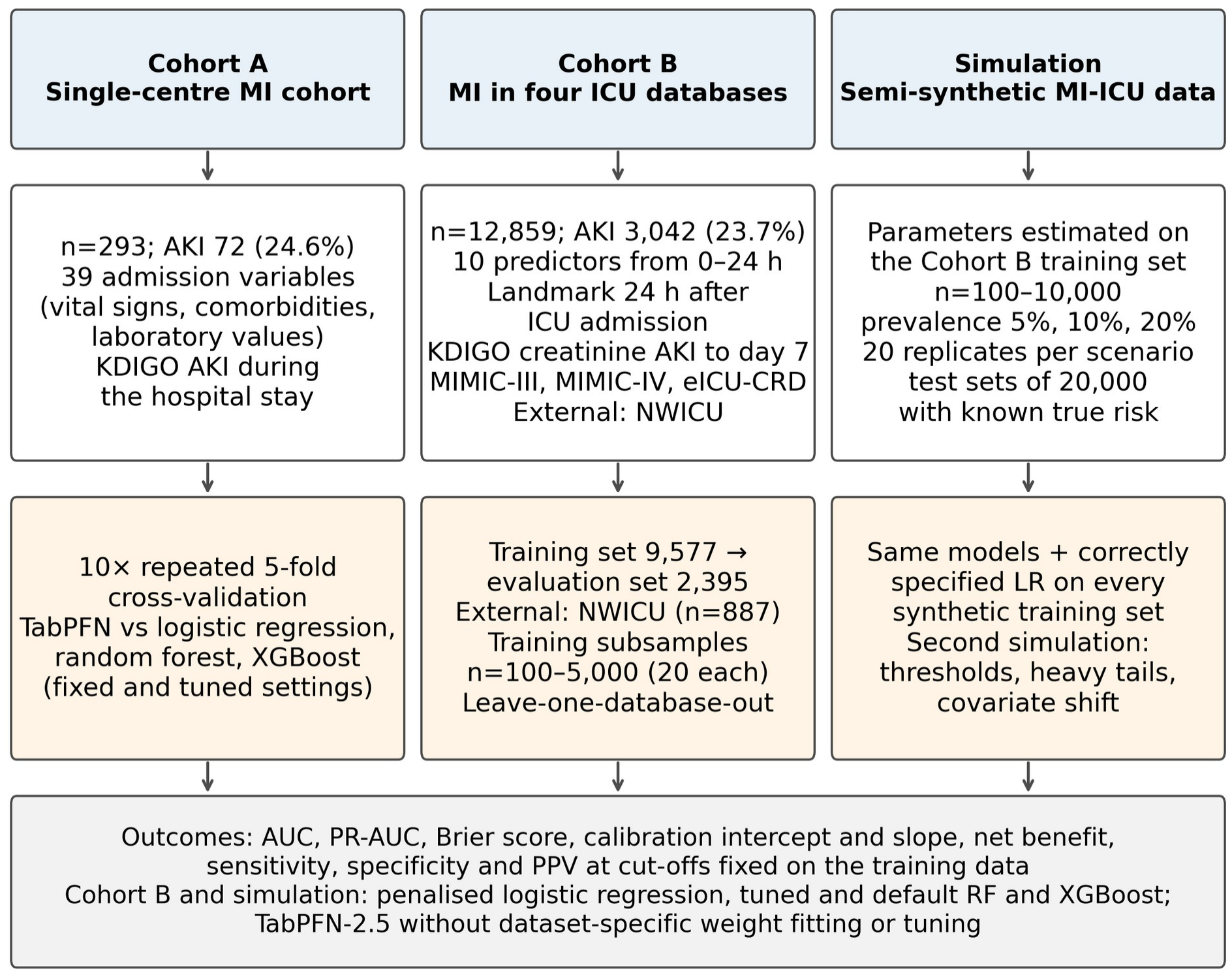
Study design. Two real-world cohorts and semi-synthetic simulations compared TabPFN with logistic regression, random forest and XGBoost for predicting acute kidney injury (AKI) after myocardial infarction (MI). ICU, intensive care unit; PPV, positive predictive value.

This study is a companion to our study of fine-tuned local language models for AKI prediction in a general ICU population.^21^ The Cohort B definitions were taken from that study; Cohort B consists of the patients with MI of its MIMIC-III, MIMIC-IV and eICU-CRD population plus patients from NWICU, which that study did not use. Cohort A has not been analysed before and does not overlap with the hospital cohort of that study. Here we ask a different question, namely whether a tabular foundation model helps when training data are scarce, using training-set subsampling, leave-one-database-out validation and two simulations.

### Cohort A: single-centre MI cohort

Cohort A comprised consecutive patients hospitalized with acute MI at the University Hospital Brandenburg an der Havel, a single centre, between October 2020 and January 2022 (297 patients). The cohort derives in part from the Myocardial Infarction Registry Brandenburg, a prospective single-centre cohort of patients admitted with acute MI;^22^ registry data were supplemented by variables extracted from the medical records. AKI during the hospital stay was staged by physicians of the study team according to the KDIGO serum creatinine criteria,^23^ with the first creatinine of the stay (usually measured in the emergency department within 24 hours of admission) as reference; patients who met AKI criteria on arrival were excluded before data export. Staging was not blinded to the predictors, a source of potential bias in the outcome domain of PROBAST+AI.^20^ Patients in whom AKI was suspected but could not be staged because creatinine values were missing were excluded (n=4). Predictors were 39 variables available at admission: age, sex, vital signs, estimated glomerular filtration rate (eGFR) at admission as reported by the hospital laboratory (CKD-EPI 2009 creatinine equation in all patients^24^), known chronic kidney disease (CKD), ST-elevation MI, eleven comorbidities, smoking and the first values of cardiac, metabolic, haematological, liver, coagulation and electrolyte laboratory tests (Table 1). Serum creatinine itself, urea, chloride and bicarbonate were not recorded as separate variables, so the Cohort B predictors could not be constructed in Cohort A and models could not be transferred between the cohorts. Treatments during the stay, such as contrast volume or nephrotoxic drugs, were not used as predictors.

**Table 1.** Characteristics of patients with and without acute kidney injury.

| **Characteristic** | **No AKI** | **AKI** |
|---|---|---|
| **Cohort A — single-centre MI cohort (n=293)** | **n=221** | **n=72** |
| Female sex, n (%) | 57 (25.8%) | 20 (27.8%) |
| Age, years, median (IQR) | 68 (56–78) | 78 (67–84) |
| Systolic blood pressure, mmHg, median (IQR) [missing, n=26] | 150 (132–165) | 138 (121–157) |
| Diastolic blood pressure, mmHg, median (IQR) [missing, n=26] | 85 (75–98) | 80 (65–95) |
| Heart rate, beats/min, median (IQR) [missing, n=7] | 82 (71–96) | 85 (72–98) |
| Temperature, °C, median (IQR) [missing, n=49] | 36 (36–37) | 36 (36–37) |
| Respiratory rate, breaths/min, median (IQR) [missing, n=113] | 16.0 (14.0–17.0) | 16.0 (14.2–16.8) |
| eGFR at admission, ml/min per 1.73 m<sup>2</sup>, median (IQR) [missing, n=3] | 72 (54–90) | 45 (36–64) |
| Known CKD, n (%) | 40 (18.1%) | 36 (50.0%) |
| STEMI, n (%) | 75 (33.9%) | 19 (26.4%) |
| Arterial hypertension, n (%) | 151 (68.3%) | 54 (75.0%) |
| Known coronary artery disease, n (%) | 77 (34.8%) | 30 (41.7%) |
| Chronic heart failure, n (%) | 78 (35.3%) | 37 (51.4%) |
| Atrial fibrillation/flutter, n (%) | 34 (15.4%) | 18 (25.0%) |
| COPD, n (%) | 7 (3.2%) | 8 (11.1%) |
| Asthma, n (%) | 5 (2.3%) | 1 (1.4%) |
| Diabetes mellitus, n (%) | 52 (23.5%) | 25 (34.7%) |
| Obesity, n (%) [missing, n=1] | 65 (29.5%) | 17 (23.6%) |
| Hyperuricaemia, n (%) | 12 (5.4%) | 6 (8.3%) |
| Malignancy, n (%) | 33 (14.9%) | 10 (13.9%) |
| Current smoking, n (%) | 38 (17.2%) | 6 (8.3%) |
| Troponin T, ng/l, median (IQR) [missing, n=21] | 93 (35–298) | 210 (82–629) |
| Creatine kinase, U/l, median (IQR) [missing, n=12] | 137 (84–275) | 174 (101–352) |
| LDL cholesterol, mmol/l, median (IQR) [missing, n=74] | 3.03 (2.24–3.69) | 2.49 (1.43–3.85) |
| HDL cholesterol, mmol/l, median (IQR) [missing, n=73] | 1.16 (0.96–1.40) | 1.13 (0.92–1.32) |
| Total cholesterol, mmol/l, median (IQR) [missing, n=124] | 4.68 (3.73–5.47) | 4.09 (3.11–5.18) |
| Lipoprotein(a), nmol/l, median (IQR) [missing, n=158] | 9.0 (4.0–40.8) | 18.9 (4.5–55.5) |
| HbA1c, %, median (IQR) [missing, n=134] | 5.75 (5.50–6.50) | 6.10 (5.60–6.50) |
| Haemoglobin, g/l, median (IQR) [missing, n=3] | 142 (130–151) | 131 (111–144) |
| Leukocytes, /nl, median (IQR) [missing, n=3] | 9.67 (7.96–12.05) | 9.74 (8.25–14.25) |
| Platelets, /nl, median (IQR) [missing, n=3] | 242 (206–286) | 235 (198–295) |
| AST, U/l, median (IQR) [missing, n=74] | 48 (29–125) | 72 (28–142) |
| ALT, U/l, median (IQR) [missing, n=72] | 28 (21–42) | 32 (20–52) |
| GGT, U/l, median (IQR) [missing, n=121] | 27 (20–53) | 45 (32–106) |
| INR, median (IQR) [missing, n=7] | 1.05 (0.99–1.15) | 1.10 (1.04–1.25) |
| aPTT, s, median (IQR) [missing, n=6] | 31 (27–39) | 32 (28–43) |
| Sodium, mmol/l, median (IQR) [missing, n=3] | 138 (136–140) | 137 (134–139) |
| Potassium, mmol/l, median (IQR) [missing, n=3] | 4.19 (3.91–4.45) | 4.49 (3.94–4.91) |
| Ionised calcium, mmol/l, median (IQR) [missing, n=73] | 1.18 (1.15–1.21) | 1.16 (1.11–1.19) |
| In-hospital death, n (%) | 17 (7.7%) | 22 (30.6%) |
| Dialysis for AKI, n (%) | 0 (0.0%) | 11 (15.3%) |
| **Cohort B — MI patients in four ICU databases (n=12,859)** | **n=9,817** | **n=3,042** |
| Age, years, median (IQR) | 69 (59–79) | 73 (63–81) |
| Female sex, n (%) | 3,731 (38.0%) | 1,173 (38.6%) |
| Median creatinine 0–24 h, µmol/l, median (IQR) | 87 (71–115) | 115 (82–168) |
| First creatinine 0–24 h, µmol/l, median (IQR) | 88 (71–115) | 115 (80–168) |
| Blood urea nitrogen, mmol/l, median (IQR) | 6.60 (4.82–10.35) | 9.28 (6.25–15.35) |
| BUN-to-creatinine ratio (conventional units), median (IQR) | 18.9 (15.0–24.6) | 19.5 (15.3–25.2) |
| Sodium, mmol/l, mean ± SD | 137.5 ± 6.9 | 137.1 ± 7.0 |
| Potassium, mmol/l, median (IQR) | 4.10 (3.80–4.40) | 4.20 (3.85–4.50) |
| Chloride, mmol/l, mean ± SD | 104.6 ± 5.3 | 104.4 ± 5.9 |
| Bicarbonate, mmol/l, mean ± SD | 23.7 ± 3.9 | 22.7 ± 4.3 |
| Database: MIMIC-III, n (%) | 1,511 (15.4%) | 538 (17.7%) |
| Database: MIMIC-IV, n (%) | 3,020 (30.8%) | 1,272 (41.8%) |
| Database: eICU-CRD, n (%) | 4,572 (46.6%) | 1,059 (34.8%) |
| Database: NWICU, n (%) | 714 (7.3%) | 173 (5.7%) |
| In-hospital death, n (%) | 737 (7.5%) | 721 (23.7%) |

Cohort A: admission values; AKI by KDIGO criteria during the hospital stay. Cohort B: values from the first 24 hours of the ICU stay; AKI by KDIGO creatinine criteria from 24 hours to day 7. Summary statistics chosen by visual histogram inspection. Missing values are given for each Cohort A variable (Cohort B: complete cases; missing values before exclusion in Supplementary Table S4). AKI, acute kidney injury; BUN, blood urea nitrogen; CKD, chronic kidney disease; eGFR, estimated glomerular filtration rate; STEMI, ST-elevation myocardial infarction.

### Cohort B: patients with MI in four ICU databases

We used the reprodICU pipeline,^25^ which maps ICU databases to a common schema, applied to MIMIC-III v1.4,^26^ MIMIC-IV v3.1,^27^ the eICU Collaborative Research Database v2.0 (208 US hospitals)^28^ and the Northwestern ICU database (NWICU) v0.1.0.^29^ We included ICU stays during a hospital stay with an acute MI code (ICD-9 410.x; ICD-10 I21–I22) in any diagnosis position. Predictions were made at a landmark 24 hours after ICU admission from data of the first 24 hours. The reference creatinine was the lowest serum creatinine within these 24 hours, because pre-admission values are not available in all databases.^30^ AKI was defined by the KDIGO creatinine criteria^23^ between the landmark and day 7: a creatinine ≥1.5 times the reference or a rise of ≥26.5 µmol/L (0.3 mg/dL) above the lowest value in the preceding 48 hours; urine output was not used. Stages 2 and 3 were ≥2.0 and ≥3.0 times the reference (or ≥354 µmol/L with a rise of ≥44 µmol/L).

We excluded, in this order, MIMIC-III stays recorded with the MetaVision system (2008– 2012; same hospital and period as MIMIC-IV), age <18 or >100 years, CKD stage 5, end-stage kidney disease or dialysis dependence, a missing predictor, no creatinine after the landmark, AKI criteria already met within the first 24 hours, and implausible creatinine values; we then kept the first eligible ICU stay of each patient (Supplementary Table S1). The ten predictors were age, sex, the median and the first serum creatinine, the median blood urea nitrogen (BUN), the BUN-to-creatinine ratio and the median sodium, potassium, chloride and bicarbonate. Because reprodICU does not map bicarbonate for NWICU, it was taken from the raw NWICU laboratory table (total CO₂); its timing was checked against sodium, which agreed with the reprodICU value in 92% of stays. Missing values by database and the patients excluded for lack of a creatinine after the landmark are described in Supplementary Tables S4–S5, and creatinine sampling frequency in Supplementary Table S6.

### Models

Logistic regression was penalised (ridge), with log-transformed creatinine, BUN and BUN-to-creatinine ratio, and its penalty was chosen by five-fold cross-validation of the log loss. Its complexity was scaled to the number of events by a rule fixed in advance: cubic B-splines for all continuous predictors (55 parameters) only with at least ten events per parameter, otherwise linear terms. Random forest and XGBoost were tuned by randomized search (10 and 20 settings) with three-fold cross-validation of the area under the receiver operating characteristic curve (AUC) on the training data only. TabPFN-2.5 (tabpfn package 6.2; default classifier checkpoint) was used with its default settings and the whole training set as context.^15,16^ TabPFN was deliberately not tuned: its intended use is without dataset-specific tuning, which is what makes it attractive for hospitals without data-science support, and tuning on few events is unreliable. Because the comparators were tuned, this choice favours them. This checkpoint was pre-trained on synthetic data and fine-tuned by its developers on 43 public real-world datasets that do not include the databases used here; to exclude benefits from such exposure, we repeated all Cohort B analyses with the checkpoint trained on synthetic data only. All training sets (at most 11,972 patients) were within the range for which TabPFN-2.5 was developed (50,000 samples). As sensitivity analyses, we fitted spline logistic regression with a fixed penalty and random forest and XGBoost with default settings. No method used class weighting or resampling, because these distort predicted risks.^31^ Because Cohort A had only 72 events, its primary comparators used fixed settings as in our previous study (random forest with 300 trees and depth 8, XGBoost with 200 trees and depth 4) and logistic regression with linear terms and cross-validated penalty; tuned random forest and XGBoost (nested cross-validation) served as sensitivity analyses. Logistic regression and random forest received training-fold median imputation with missing-value indicators, whereas XGBoost and TabPFN handled missing values natively. Details are given in Supplementary Methods S1.

### Validation

In Cohort A, performance was estimated by stratified five-fold cross-validation repeated ten times. Because each repetition predicts every patient exactly once, the AUC, DeLong 95% CI and paired DeLong test were computed within each repetition and summarised across repetitions. In Cohort B, the patients from MIMIC-III, MIMIC-IV and eICU-CRD were split once into a training set (80%, n=9,577) and an evaluation set (20%, n=2,395), stratified by database and AKI. NWICU (n=887), a hospital not represented in the training data, served as external validation set. To study training-set size, we drew 20 stratified random subsamples of 100, 250, 500, 1,000, 2,000, 5,000 patients from the training set, refitted and re-tuned every model on each subsample and evaluated it on the same evaluation set and on NWICU; we report the distribution of the paired AUC differences between TabPFN and each comparator. Each database was also left out in turn (leave-one-database-out validation).^32^ Sensitivity analyses addressed cohort selection (patients without a creatinine after the landmark counted as having no AKI; MI as primary diagnosis; non-surgical admissions), the outcome (AKI onset more than 48 hours after ICU admission; AKI stage 2–3) and the predictor set (creatinine variables only; all except creatinine variables). Global explanations were obtained by permutation importance and partial dependence.

### Simulation study

The simulations followed the ADEMP framework^33^ and the data-generating process of our previous study,^21^ with all parameters re-estimated on the Cohort B training set. In the main simulation, predictors were drawn from a Gaussian copula with log-normal creatinine and BUN; the outcome followed a logistic model with the estimated main effects, the 7 of ten prespecified pairwise interactions that were significant in the training data, three random site effects and an intercept calibrated to the target prevalence (Supplementary Table S14). Training sets of 100, 250, 500, 1,000, 2,000, 5,000, 10,000 patients were crossed with AKI prevalences of 5%, 10% and 20% (20 replicates per scenario), each tested on an independent set of 20,000 patients. Because a logistic data-generating model may favour regression, a correctly specified logistic regression served as upper reference, and a second simulation used a structure unlike the comparators’ assumptions: heavy-tailed predictors (t copula), outcome risk driven by threshold effects only, and a covariate-shifted test set (age, creatinine and BUN +0.5 SD; Supplementary Methods S3). Performance measures were the AUC, the calibration slope, the Brier score and the root mean squared prediction error relative to the true risk (rMSPE); the AUC of the true risk served as the upper bound. Every model was also applied to the real Cohort B evaluation set (synthetic-to-real transfer).

### Statistical analysis

Continuous variables were assessed by visual inspection of histograms (Supplementary Figures S1–S2), without normality tests, and are reported as mean ± SD if approximately symmetric with n≥100 per group and as median (interquartile range) otherwise. Discrimination was measured with the AUC (percentile bootstrap 95% CI, 2,000 resamples) and the area under the precision–recall curve (PR-AUC); AUCs on the same patients were compared with the DeLong test.^34^ Calibration was assessed with the calibration intercept, the calibration slope, decile calibration plots and the Brier score.^35^ Cut-offs (event rate of the training data and Youden index of cross-validated training predictions; Supplementary Table S7) were fixed before the evaluation data were seen. Clinical usefulness was assessed by decision curve analysis^36^ for threshold probabilities of 5%–50%. Subgroups were defined by sex, age (<65 vs ≥65 years) and database. Simulation results are given as means with Monte Carlo standard errors (MCSE) of the paired differences. Because many comparisons were made without adjustment for multiplicity, P values are descriptive. Analyses used Python 3.10 with scikit-learn 1.6, XGBoost 3.2, statsmodels and tabpfn 6.2.

## Results

### Study cohorts

In Cohort A, 72 of 293 patients (24.6%) developed AKI (stage 1, 47; stage 2, 7; stage 3, 18), and 11 required dialysis. Patients with AKI were older, more often had known CKD, and had lower eGFR and blood pressure and higher troponin T at admission (Table 1); 22 of 72 died in hospital. Five variables were missing in more than 30% of patients. Cohort B comprised 12,859 patients with MI (MIMIC-III 2,049, MIMIC-IV 4,292, eICU-CRD 5,631, NWICU 887), of whom 3,042 (23.7%) developed AKI between 24 hours and 7 days (stage 2 or 3: 660; median 42 hours after ICU admission). AKI was more frequent in MIMIC-III and MIMIC-IV (26.3% and 29.6%) than in eICU-CRD and NWICU (18.8% and 19.5%); the MIMIC databases had more surgical and cardiac-surgery admissions, whereas creatinine sampling after the landmark (median 1.2–2.4 measurements per ICU day) showed no consistent relation to AKI frequency (Supplementary Table S6). Another 4,849 otherwise eligible patients had no creatinine after the landmark; they were younger, had lower creatinine and shorter ICU stays (Supplementary Table S5).

### Discrimination and calibration with the full training data

In Cohort A, the mean cross-validated AUC was 0.79 for TabPFN (95% CI 0.73–0.84), 0.77 for random forest, 0.75 for XGBoost and 0.75 for logistic regression (Figure 2a; Table 2). TabPFN had a higher AUC than random forest, XGBoost and logistic regression in all ten repetitions; the median paired differences were +0.013, +0.036 and +0.033 (median DeLong P = 0.340, P = 0.083 and P = 0.108). Tuned tree ensembles, the synthetic-only TabPFN checkpoint and imputation did not change this pattern (Supplementary Table S8). TabPFN also had the highest PR-AUC (0.54 vs 0.50–0.52) and the lowest Brier score (0.150 vs 0.153–0.179; Table 2). Missingness was associated with AKI: ionized calcium, measured by blood gas analysis, was missing in 30% of patients without and 8% of patients with AKI (Supplementary Table S3). Calibration slopes were 0.87 for TabPFN, 0.62 for logistic regression, 1.19 for random forest and 0.35 for XGBoost.

**Figure 2.**
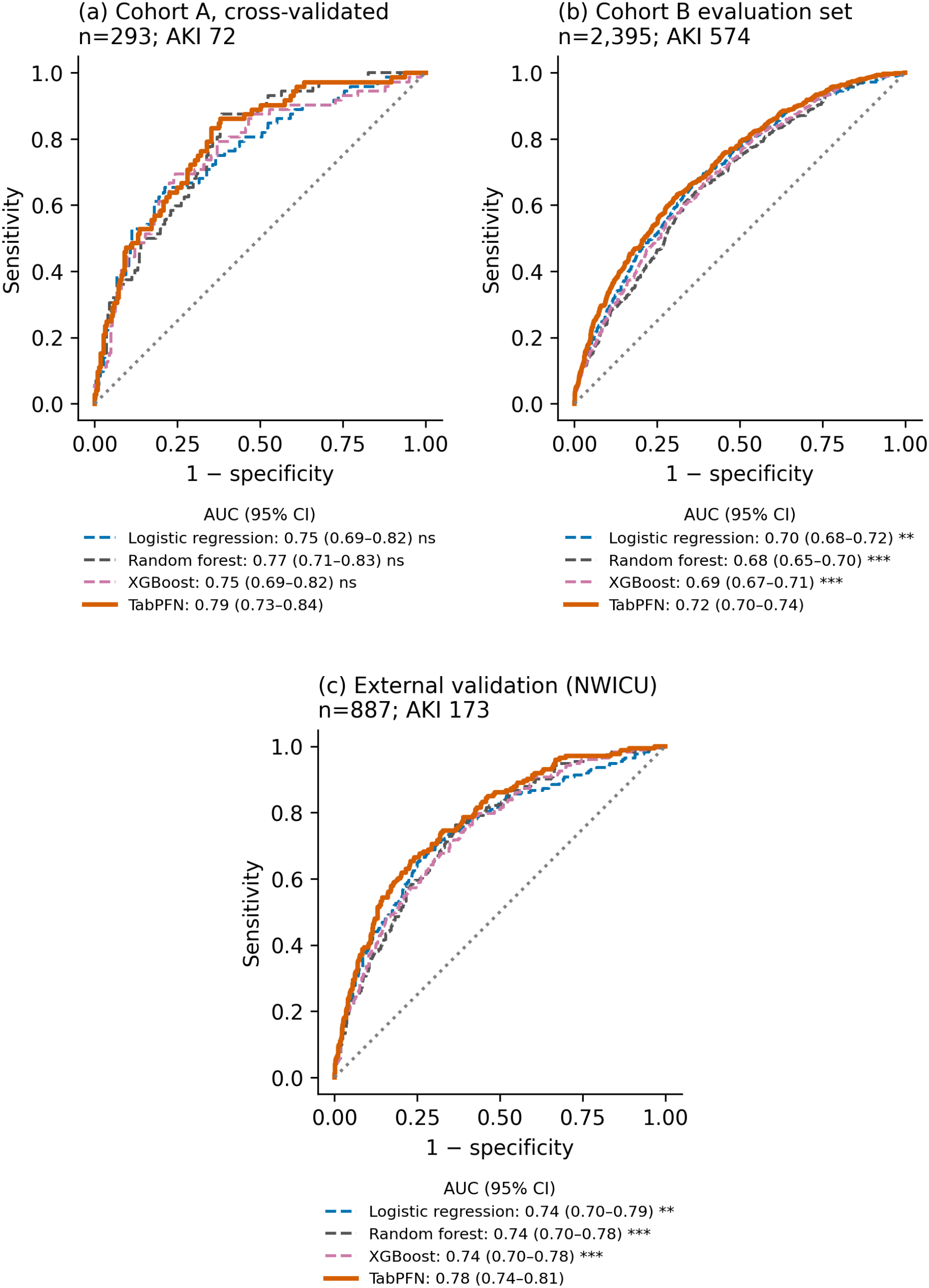
Receiver operating characteristic curves. (a) Cohort A, out-of-fold predictions of 10 × 5-fold cross-validation (mean over repetitions); (b) Cohort B evaluation set; (c) external validation at NWICU. Sample sizes and AKI events are given in the panel titles; legends give the AUC with 95% CI. Stars indicate the DeLong test against TabPFN (descriptive): *P<0.05, **P<0.01, ***P<0.001; ns, not significant. The dotted diagonal indicates chance.

**Table 2.**
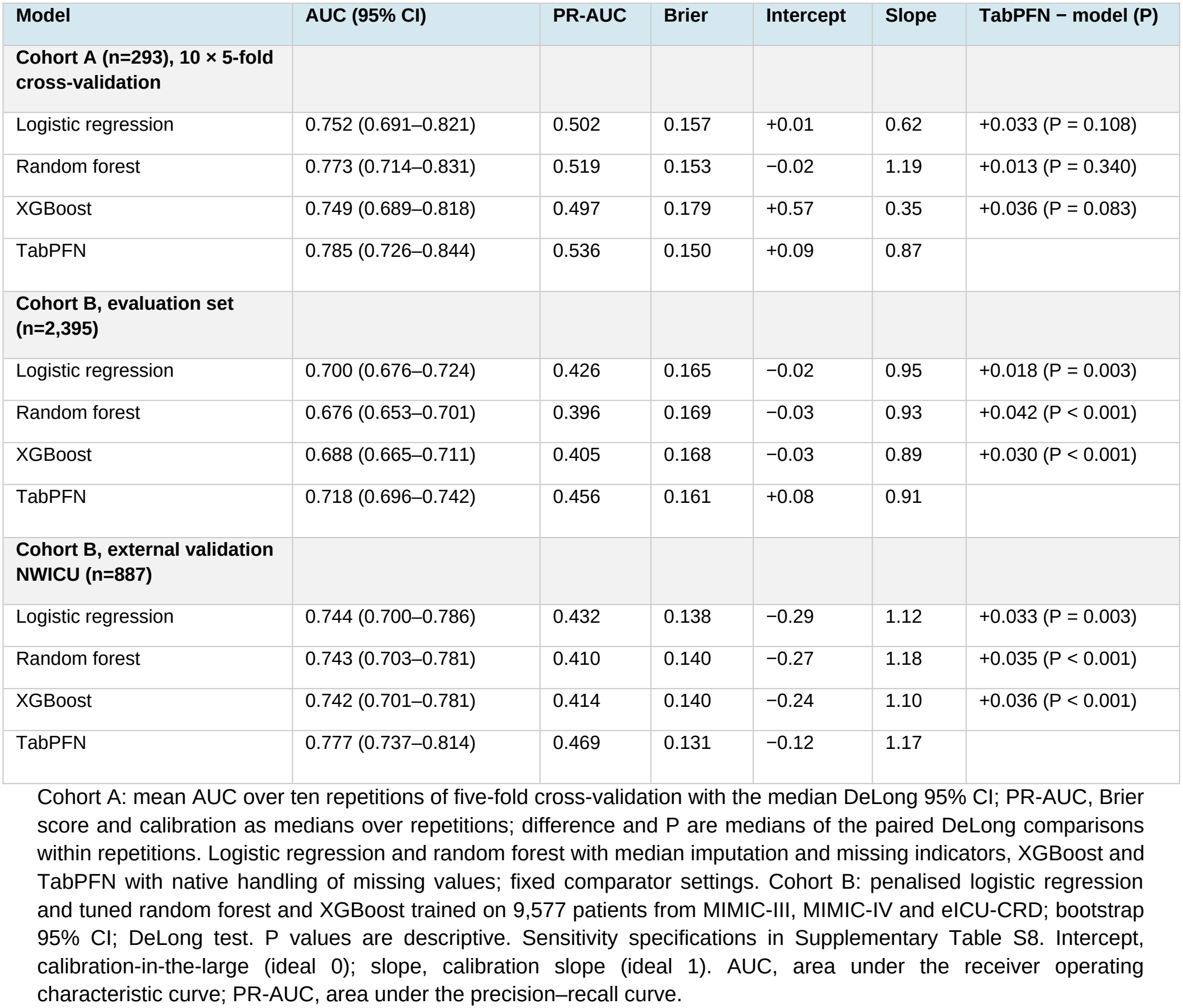
Discrimination and calibration with the full training data.

In Cohort B, trained on 9,577 patients, TabPFN discriminated best on the evaluation set (AUC 0.718, 95% CI 0.696–0.742) ahead of logistic regression (0.700), XGBoost (0.688) and random forest (0.676; differences +0.018, +0.030, +0.042), and at the external hospital NWICU (AUC 0.777, 95% CI 0.737–0.814, vs 0.742–0.744; Figure 2b–c). TabPFN also had the highest PR-AUC (0.456 vs 0.396–0.426; NWICU 0.469 vs 0.410–0.432) and the lowest Brier score (0.161 vs 0.165–0.169; NWICU 0.131 vs 0.138–0.140; Table 2). The synthetic-only checkpoint gave 0.718 and 0.777, and default tree ensembles and fixed-penalty spline regression performed like the primary comparators (Supplementary Table S8). Calibration slopes on the evaluation set were 0.89–0.95; at NWICU, where AKI was less frequent, all models overestimated risk (calibration intercept −0.29 to −0.12; Figure 3a–b). TabPFN had a slightly higher net benefit at threshold probabilities above about 20% (Figure 3c). At the cut-off fixed in advance on the training data (Youden index), TabPFN detected 66.7% of patients with AKI on the evaluation set, compared with 61.3%–65.0% for the comparators, with a specificity of 63.9% (61.8%–66.1%); at NWICU, sensitivity was 71.7% (65.9%–71.7%) and specificity 68.8% (66.4%–69.0%; Supplementary Table S7). Different random seeds changed its AUC by at most 0.001; subgroup results are given in Supplementary Table S12.

**Figure 3.**
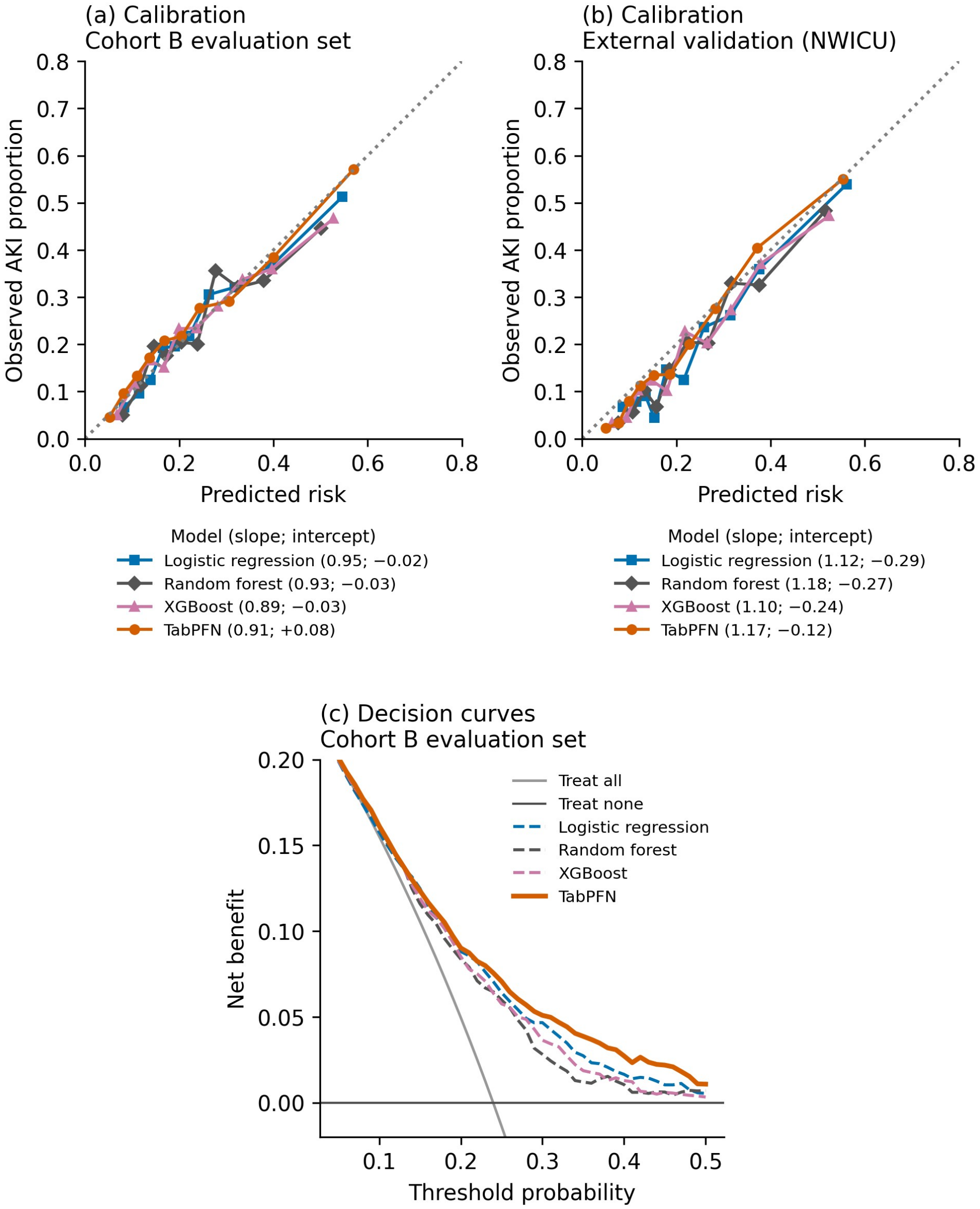
Calibration and clinical usefulness in Cohort B. Observed AKI proportion against mean predicted risk in deciles of predicted risk on (a) the evaluation set (n=2,395) and (b) the external NWICU data (n=887); the dotted line indicates perfect calibration. (c) Decision curves on the evaluation set: net benefit across threshold probabilities compared with treating all and treating no patients.

### Training-set size

Discrimination increased with training-set size for all methods, and TabPFN had the highest mean AUC at every size, on the evaluation set and at NWICU (Figure 4; Table 3). Against the best comparator at each size, chosen post hoc among all six comparator specifications, the mean paired AUC difference with 250–5,000 training patients was +0.019 to +0.024 on the evaluation set (TabPFN higher in 85%–100% of subsamples) and +0.015 to +0.034 at NWICU; with all 9,577 patients it was +0.018. The advantage was thus similar across sizes and became more consistent, not larger, with more data. With 100 patients it was +0.010 (-0.033 to +0.041; TabPFN higher in 65%) (Table 3; Supplementary Table S10; Supplementary Figure S3). At this size (about 24 events), the mean AUC was 0.647 for TabPFN, 0.623 for random forest, 0.602 for XGBoost and 0.637 for logistic regression. The mean AUC of TabPFN trained on 1,000 patients reached that of the best comparator trained on all 9,577. Median calibration slopes at n=100 and n=500 were 0.92 and 0.99 for TabPFN, 0.73 and 0.99 for random forest, 0.95 and 1.02 for logistic regression and 0.38 and 0.67 for XGBoost (Supplementary Table S9).

**Figure 4.**
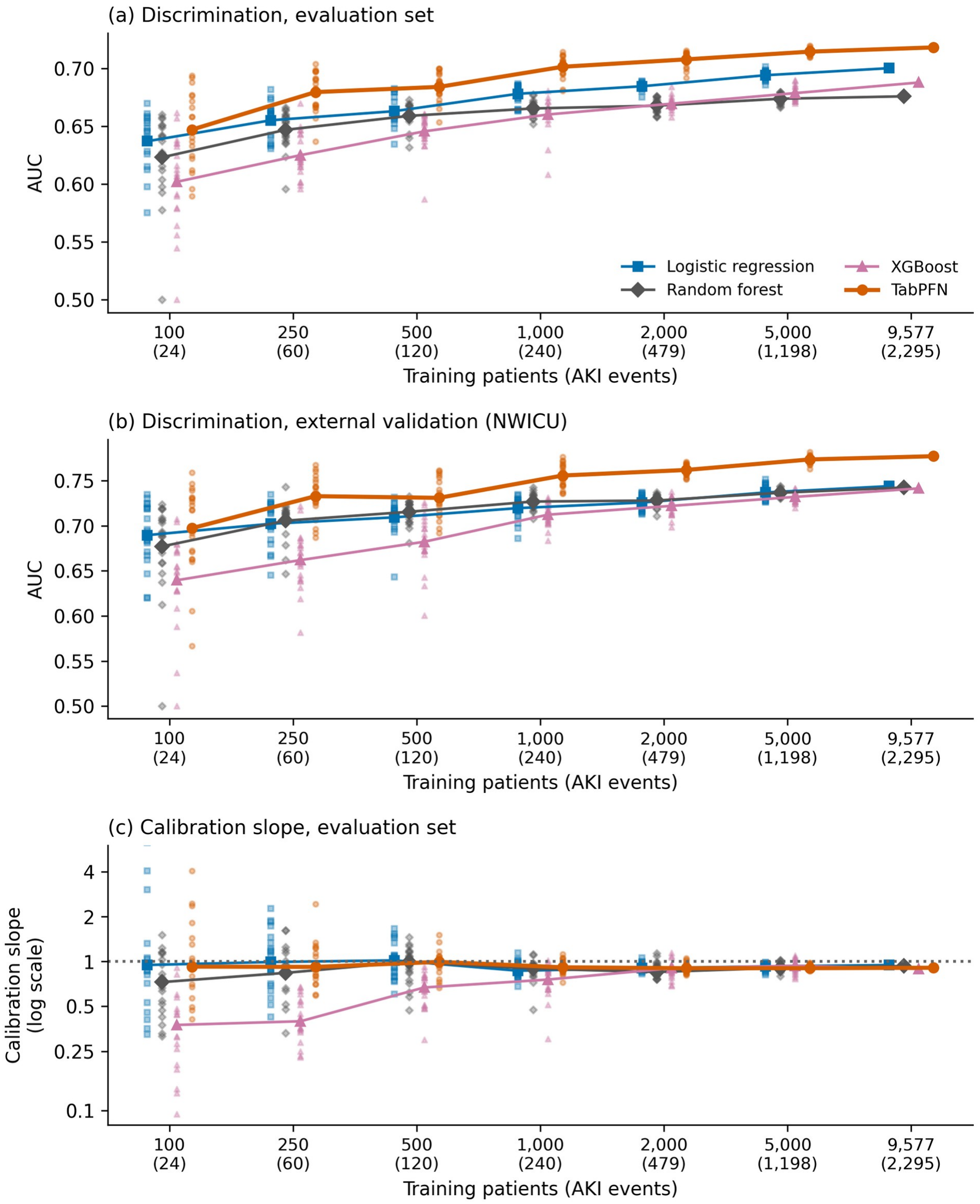
Performance by training-set size in Cohort B. AUC on (a) the evaluation set and (b) the external NWICU data and (c) calibration slope (log scale; ideal 1, dotted line) of models trained on stratified random subsamples of the training set. Small symbols show the 20 subsamples per size, large symbols connected by lines the mean (AUC) or median (slope); the rightmost point is the full training set. The x-shown because the subsamples overlap; the paired differences are shown in Supplementary Figure S3.axis gives the number of training patients and, in parentheses, AKI events. No significance tests are shown because the subsamples overlap; the paired differences are shown in Supplementary Figure S3.

**Table 3.** Cohort B: mean AUC by training-set size (evaluation set and external validation)

| **Training n** | **Events** | **LR** | **RF** | **XGBoost** | **TabPFN** | **TabPFN − best comparator (2.5th–97.5th pct)** | **NWICU: TabPFN / best other** |
|---|---|---|---|---|---|---|---|
| 100 | 24 | 0.637 | 0.623 | 0.602 | 0.647 | +0.010 (−0.033 to +0.041) | 0.697 / 0.690 |
| 250 | 60 | 0.655 | 0.647 | 0.625 | 0.680 | +0.024 (−0.006 to +0.055) | 0.733 / 0.706 |
| 500 | 120 | 0.663 | 0.659 | 0.646 | 0.684 | +0.021 (−0.001 to +0.047) | 0.731 / 0.716 |
| 1,000 | 240 | 0.678 | 0.665 | 0.660 | 0.701 | +0.023 (+0.014 to +0.035) | 0.756 / 0.727 |
| 2,000 | 479 | 0.685 | 0.668 | 0.670 | 0.708 | +0.021 (+0.010 to +0.033) | 0.762 / 0.728 |
| 5,000 | 1198 | 0.694 | 0.674 | 0.679 | 0.715 | +0.019 (+0.015 to +0.027) | 0.774 / 0.737 |
| 9,577 | 2,295 | 0.700 | 0.676 | 0.688 | 0.718 | — | 0.777 / 0.744 |

Mean over 20 stratified random subsamples of the training set per size (one fit with all 9,577 patients); every model was refitted and XGBoost and random forest re-tuned on each subsample. Paired difference: mean and 2.5th–97.5th percentiles of the 20 differences on the same evaluation patients, against the comparator specification (primary or sensitivity) with the highest mean AUC at that size, chosen post hoc. Calibration slopes and all specifications in Supplementary Tables S9–S10. LR, penalised logistic regression; RF, random forest.

### Leave-one-database-out validation and sensitivity analyses

When each database was left out in turn, TabPFN had the highest AUC in all four (Figure 5a; Table 4): MIMIC-III 0.708 (comparators 0.679–0.696); MIMIC-IV 0.673 (comparators 0.637–0.657); eICU-CRD 0.731 (comparators 0.702–0.714); NWICU 0.779 (comparators 0.743–0.750). The synthetic-only checkpoint differed from the default by at most 0.001. Calibration varied with the AKI prevalence of the left-out database for all models (calibration intercept −0.42 to +0.34); MIMIC-III and MIMIC-IV come from the same hospital.

**Figure 5.**
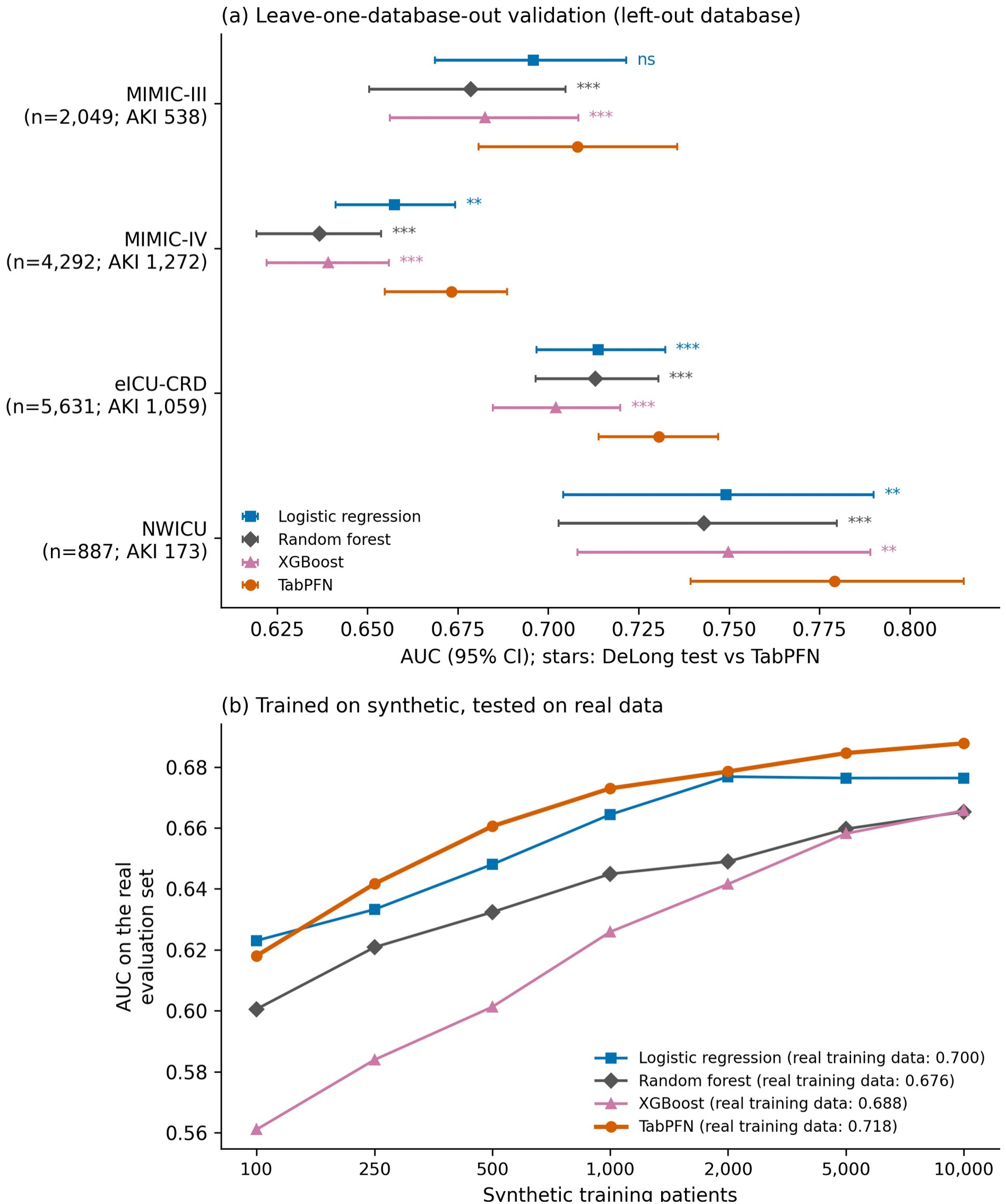
Transportability. (a) Leave-one-database-out validation: AUC with bootstrap 95% CI of models trained on the other three databases; stars indicate the DeLong test against TabPFN (descriptive; *P<0.05, **P<0.01, ***P<0.001; ns, not significant). (b) Synthetic-to-real transfer: mean AUC on the real Cohort B evaluation set of models trained on simulated data, by synthetic training-set size; the legend gives the AUC after training on the real training set.

**Table 4.** Leave-one-database-out validation.

| **Model** | **AUC (95% CI)** | **Intercept** | **Slope** | **TabPFN − model (P)** |
|---|---|---|---|---|
| **Left out: MIMIC-III (n=2,049; AKI 538)** |  |  |  |  |
| Logistic regression | 0.696 (0.669–0.722) | +0.23 | 1.02 | +0.012 (P = 0.109) |
| Random forest | 0.679 (0.651–0.705) | +0.20 | 1.00 | +0.029 (P < 0.001) |
| XGBoost | 0.683 (0.656–0.708) | +0.19 | 0.94 | +0.026 (P < 0.001) |
| TabPFN | 0.708 (0.681–0.736) | +0.30 | 0.93 |  |
| **Left out: MIMIC-IV (n=4,292; AKI 1,272)** |  |  |  |  |
| Logistic regression | 0.657 (0.641–0.674) | +0.33 | 0.67 | +0.016 (P = 0.003) |
| Random forest | 0.637 (0.619–0.654) | +0.34 | 0.68 | +0.036 (P < 0.001) |
| XGBoost | 0.639 (0.622–0.656) | +0.31 | 0.67 | +0.034 (P < 0.001) |
| TabPFN | 0.673 (0.655–0.689) | +0.33 | 0.73 |  |
| **Left out: eICU-CRD (n=5,631; AKI 1,059)** |  |  |  |  |
| Logistic regression | 0.714 (0.697–0.732) | −0.42 | 1.15 | +0.017 (P < 0.001) |
| Random forest | 0.713 (0.696–0.730) | −0.36 | 1.19 | +0.018 (P < 0.001) |
| XGBoost | 0.702 (0.685–0.720) | −0.36 | 0.98 | +0.029 (P < 0.001) |
| TabPFN | 0.731 (0.714–0.747) | −0.21 | 1.02 |  |
| **Left out: NWICU (n=887; AKI 173)** |  |  |  |  |
| Logistic regression | 0.749 (0.704–0.790) | −0.29 | 1.15 | +0.030 (P = 0.008) |
| Random forest | 0.743 (0.703–0.780) | −0.26 | 1.17 | +0.036 (P < 0.001) |
| XGBoost | 0.750 (0.708–0.789) | −0.23 | 1.17 | +0.029 (P = 0.003) |
| TabPFN | 0.779 (0.739–0.815) | −0.12 | 1.20 |  |

In the sensitivity analyses of cohort selection, TabPFN had the highest AUC in all 4 analyses on both test sets, with margins over the best comparator of +0.013 to +0.040 (Supplementary Table S11). When patients without a creatinine after the landmark were counted as having no AKI, AUCs rose for all models (TabPFN 0.734 and 0.807). For late AKI (onset >48 hours after ICU admission) TabPFN reached 0.642 (best comparator 0.630), and for AKI stage 2–3 0.767 (0.762). The creatinine variables alone gave AUCs of 0.676–0.695, and all other predictors without creatinine 0.653–0.675. In the permutation analysis, the median creatinine was the most important predictor for all three models examined, followed by the first creatinine (TabPFN, XGBoost) or BUN (logistic regression) (Supplementary Figure S4).

### Simulation

The simulated data reproduced the discrimination achievable in the real data: the true-risk AUC was 0.703–0.725, compared with 0.692 for the data-generating model on the real evaluation set. The best comparator in almost every scenario was penalised logistic regression. The mean paired AUC difference between TabPFN and the best comparator, chosen post hoc per scenario, was −0.031 to +0.009 (MCSE ≤0.009); it was positive in 17 of 21 scenarios and exceeded two MCSE in 13 (Figure 6; Table 5; Supplementary Table S16); with 100 training patients TabPFN was worse (-0.031 to −0.014). The correctly specified logistic regression, which knew the true terms, was less accurate than TabPFN with small training sets (difference up to +0.111 in favour of TabPFN) and slightly more accurate with ≥2,000–5,000 patients (up to 0.004). TabPFN’s predictions were closest to the true risk among the realistic models (mean rMSPE 0.057 vs 0.061–0.102). With ≤500 training patients, its median calibration slope was 0.93, compared with 1.18 (logistic regression), 0.28 (XGBoost) and 0.73 (random forest). Trained on synthetic data and tested on the real evaluation set, TabPFN reached 0.688 (n=10,000) and the comparators 0.665–0.676 (Figure 5b).

**Figure 6.**
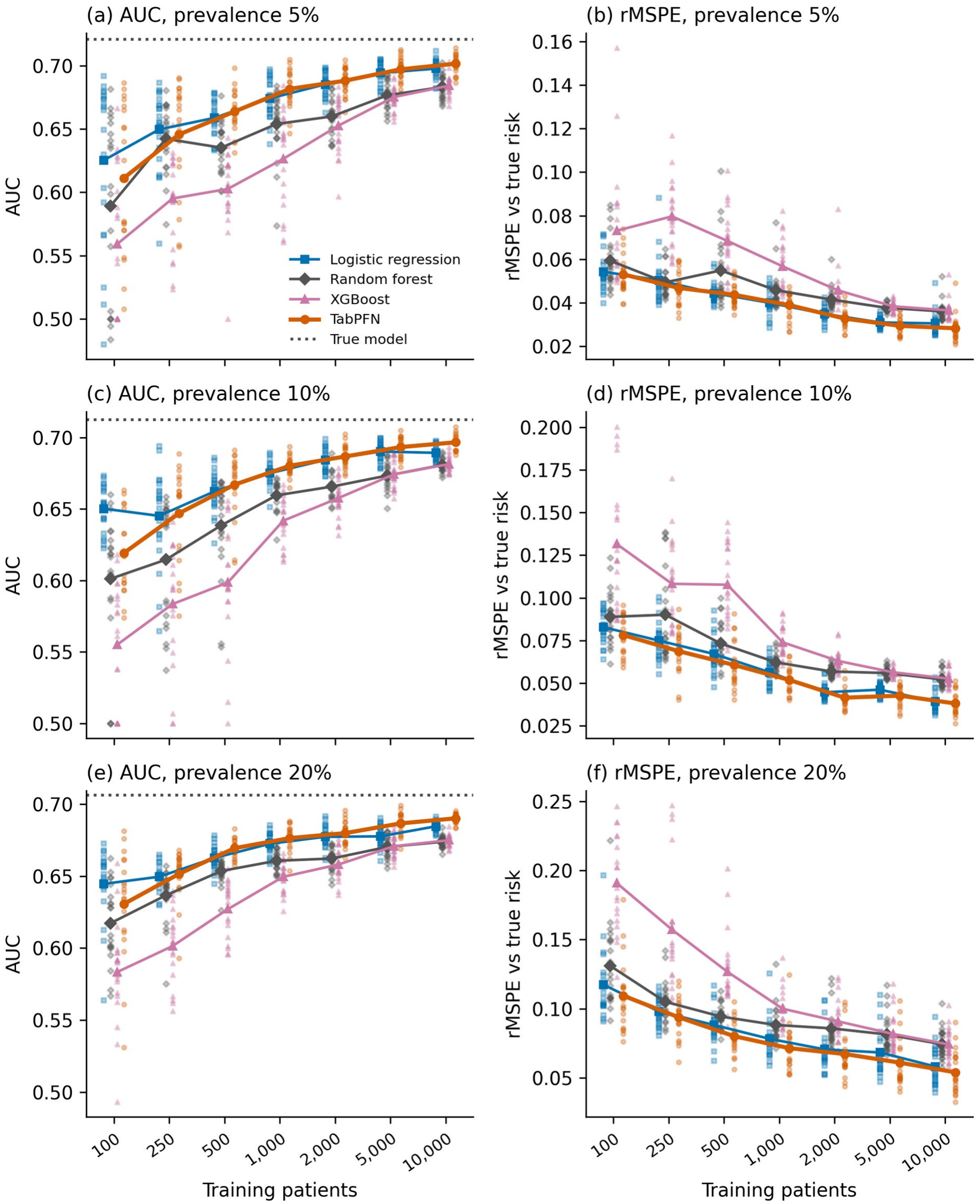
Simulation. AUC (left; a, c, e) and root mean squared prediction error against the true risk (rMSPE; right; b, d, f) by training-set size at AKI prevalences of 5% (a, b), 10% (c, d) and 20% (e, f). Small symbols show individual replicates (20 per scenario), large symbols connected by lines the means; the dotted line shows the AUC of the true risk. Each model was tested on an independent synthetic test set of 20,000 patients.

**Table 5.** Simulation: mean AUC by training-set size and prevalence.

| **Training n** | **Events** | **True risk** | **LR** | **RF** | **XGBoost** | **TabPFN** | **Correct LR** | **TabPFN − best (MCSE)** |
|---|---|---|---|---|---|---|---|---|
| **Prevalence 5%** |  |  |  |  |  |  |  |  |
| 100 | 5 | 0.721 | 0.625 | 0.589 | 0.559 | 0.611 | 0.500 | −0.014 (0.007) |
| 250 | 13 | 0.723 | 0.650 | 0.642 | 0.595 | 0.646 | 0.596 | −0.004 (0.006) |
| 500 | 26 | 0.714 | 0.659 | 0.635 | 0.603 | 0.664 | 0.629 | +0.005 (0.003) |
| 1,000 | 48 | 0.723 | 0.674 | 0.654 | 0.626 | 0.682 | 0.658 | +0.008 (0.001) |
| 2,000 | 101 | 0.720 | 0.685 | 0.660 | 0.653 | 0.688 | 0.684 | +0.003 (0.001) |
| 5,000 | 258 | 0.721 | 0.694 | 0.677 | 0.675 | 0.697 | 0.699 | +0.003 (0.001) |
| 10,000 | 503 | 0.725 | 0.698 | 0.683 | 0.684 | 0.702 | 0.706 | +0.004 (0.001) |
| **Prevalence 10%** |  |  |  |  |  |  |  |  |
| 100 | 10 | 0.713 | 0.650 | 0.601 | 0.555 | 0.619 | 0.560 | −0.031 (0.006) |
| 250 | 24 | 0.713 | 0.645 | 0.615 | 0.583 | 0.647 | 0.612 | +0.002 (0.004) |
| 500 | 50 | 0.716 | 0.662 | 0.639 | 0.599 | 0.667 | 0.638 | +0.005 (0.002) |
| 1,000 | 100 | 0.712 | 0.675 | 0.660 | 0.642 | 0.680 | 0.673 | +0.005 (0.001) |
| 2,000 | 202 | 0.707 | 0.684 | 0.666 | 0.658 | 0.687 | 0.688 | +0.002 (0.001) |
| 5,000 | 503 | 0.714 | 0.690 | 0.673 | 0.674 | 0.693 | 0.697 | +0.003 (0.001) |
| 10,000 | 1004 | 0.712 | 0.689 | 0.681 | 0.681 | 0.697 | 0.699 | +0.007 (0.001) |
| **Prevalence 20%** |  |  |  |  |  |  |  |  |
| 100 | 22 | 0.704 | 0.645 | 0.617 | 0.583 | 0.631 | 0.579 | −0.014 (0.009) |
| 250 | 50 | 0.703 | 0.650 | 0.637 | 0.601 | 0.652 | 0.629 | +0.002 (0.004) |
| 500 | 101 | 0.705 | 0.663 | 0.653 | 0.627 | 0.669 | 0.661 | +0.007 (0.001) |
| 1,000 | 203 | 0.706 | 0.672 | 0.661 | 0.649 | 0.676 | 0.676 | +0.004 (0.001) |
| 2,000 | 400 | 0.707 | 0.677 | 0.662 | 0.658 | 0.680 | 0.683 | +0.003 (0.001) |
| 5,000 | 994 | 0.709 | 0.678 | 0.670 | 0.671 | 0.687 | 0.689 | +0.009 (0.001) |
| 10,000 | 1997 | 0.707 | 0.684 | 0.674 | 0.675 | 0.690 | 0.692 | +0.006 (0.000) |

20 replicates per scenario; each model evaluated on an independent synthetic test set of 20,000 patients with known true risk. Correct LR: unpenalised logistic regression with exactly the terms of the data-generating model (upper reference). TabPFN − best: mean paired AUC difference against the comparator specification with the highest mean AUC in that scenario (chosen post hoc, excluding the correct LR) with Monte Carlo standard error. All measures and specifications in Supplementary Tables S15–S16; second simulation in Supplementary Table S17.

In the second simulation with threshold effects and heavy tails (true-risk AUC 0.75– 0.76), the paired AUC difference between TabPFN and the best comparator was −0.021 to +0.003 on in-distribution test sets and −0.022 to +0.003 under covariate shift (MCSE ≤0.006; Supplementary Table S17).

## Discussion

In patients with MI, the tabular foundation model TabPFN, used without dataset-specific weight fitting or hyperparameter tuning, discriminated AKI better than penalised logistic regression and tuned or default tree ensembles in four ICU databases: on the evaluation set, at an external hospital and in each leave-one-database-out analysis. It had the highest AUC and precision–recall AUC and the lowest Brier score in every test set, with calibration similar to the comparators, and the gain of about 0.02 AUC was consistent from 250 to 5,000 training patients. At the cut-off fixed in advance, it detected more patients with AKI on the evaluation set than any comparator, with a specificity within the range of the comparators. In our hospital cohort, TabPFN had the highest AUC in every repetition of cross-validation, although the differences were not statistically significant. Contrary to our hypothesis, the advantage was not larger with small training sets, and in two simulations with known true risk TabPFN and penalised logistic regression performed similarly.

To our knowledge, this is one of the first systematic evaluations of a tabular foundation model on clinical data. Our findings extend the benchmark results of TabPFN^15,16^ to a clinical outcome, to external hospitals and to comparisons with fairly specified comparators. A recent TabPFN model for AKI from routine admission data reported good external performance,^17^ and machine-learning models for AKI after MI have used similar ICU databases.^11,12^ Most of these studies compared untuned or class-weighted comparators within one data source. With many spline terms and a fixed penalty, logistic regression was poorly calibrated with few events (sensitivity analysis), which would have made TabPFN look particularly advantageous for small samples. Once the regression’s complexity was matched to the number of events and its penalty chosen by cross-validation, it was as well calibrated as TabPFN and, in the simulations, nearly as discriminating. This illustrates how strongly comparisons with small samples depend on how the comparators are configured, and supports the observation that flexible methods rarely outperform well-specified regression.^13,14^

Why TabPFN was better by about 0.02 AUC in the real data but by at most 0.01 in the simulations is not clear. The simulated data were smooth, with a logistic or threshold risk structure derived from the same predictors, whereas real data contain measurement artefacts, rounding, outliers and dependencies between laboratory values that a model pre-trained on diverse synthetic datasets may handle better. TabPFN approximates Bayesian prediction under a broad prior,^15^ and the checkpoint trained only on synthetic data performed identically, which argues against an advantage from exposure to similar real data during pre-training. Global explanations showed that all models relied mainly on creatinine; this matters because the outcome is itself defined by creatinine. The 24-hour creatinine trend partly extrapolates a change that is already under way, so the models in part predict the continuation of an early creatinine rise. Discrimination was lower for AKI with onset after 48 hours, consistent with a large contribution of such short-term extrapolation, and this incorporation of the outcome measure into the predictors affects all models alike.

Strengths of this study are the combination of a clinical cohort, four databases with an external validation hospital, repeated subsampling of real training data with paired comparisons, two simulations with known true risk, and comparators with event-scaled complexity, tuned and default settings and no class weighting. Because the comparators were tuned on the training data whereas TabPFN was used with its default settings, the comparison was conservative for TabPFN; tuning TabPFN might improve it further but would remove its main practical advantage.

This study has limitations. Cohort A was small (293 patients, 72 events) and came from one centre; AKI was staged without blinding to the predictors, and missingness was informative: values missing because a test was not considered necessary reflect local practice, so the Cohort A results should not be generalized. In Cohort B, AKI was defined by creatinine alone with the lowest value of the first ICU day as reference, which misses earlier AKI and AKI defined by urine output;^30^ patients without a creatinine after the landmark were excluded, and creatinine sampling differed between databases, so outcome ascertainment may have depended on clinical practice. MI was identified by discharge codes in any position, including type 2 MI and MI after cardiac surgery, although sensitivity analyses restricted to MI as primary diagnosis and to non-surgical admissions gave similar results. Transportability is limited: MIMIC-III and MIMIC-IV come from the same hospital, NWICU is a single US academic centre with a different case mix, all databases are from the United States, and the Cohort B models could not be applied to Cohort A because creatinine was not recorded there. Contrast exposure, revascularization and nephrotoxic drugs were not available as predictors. Many comparisons were made without adjustment for multiplicity, so the DeLong P values describe rather than confirm differences. Finally, the TabPFN-2.5 weights are released under a non-commercial licence that does not permit clinical deployment without a separate licence, and TabPFN requires a graphics processing unit for efficient use.

For clinical practice, routine laboratory values at 24 hours identify patients at increased risk of AKI after MI only moderately, and any model needs local validation and recalibration before use. Because TabPFN discriminated best in every main real-data analysis, needs no tuning and runs on local hardware without transferring patient data, we recommend it for developing local prediction models, provided its licence terms permit the intended use. Penalised logistic regression with complexity matched to the number of events is a licence-free alternative that also performed well and is simpler and more transparent. Better risk prediction allows kidney-protective care, such as avoiding nephrotoxic drugs and unnecessary contrast, optimizing volume status and haemodynamics, and close monitoring of creatinine and urine output,^23^ to be focused on the patients most likely to develop AKI. Prospective studies are needed to test whether TabPFN improves prediction and patient care when used as a prediction tool in clinical practice, whether richer early data, such as contrast volume, haemodynamics and biomarkers, improve prediction, and whether model-guided kidney-protective care improves outcomes.

## Conclusion

Without dataset-specific weight fitting or hyperparameter tuning, TabPFN predicted AKI after MI in real ICU data better than fairly specified conventional models, with the highest AUC and precision–recall AUC and the lowest Brier score. It is a promising choice for local prediction models, with penalised logistic regression as a licence-free alternative. Prospective studies are needed to establish whether TabPFN improves the early recognition, care and outcomes of patients with MI at risk of AKI.

## Data Availability Statement

The intensive care data analysed in Cohort B were derived from MIMIC-III, MIMIC-IV, eICU-CRD and NWICU, which are available to credentialed users on PhysioNet (https://physionet.org) under the PhysioNet Credentialed Health Data License.^26–29^ They were harmonized with the publicly available reprodICU pipeline.^25^ The derived Cohort B dataset (predictors, outcomes, database and data split of each ICU stay) has been submitted to PhysioNet for release under the same credentialed-access license. Patient-level data of Cohort A cannot be shared publicly; this restriction is imposed by the ethics committee of the State of Brandenburg, Germany and German data protection law. Deidentified data of Cohort A are available from the corresponding author on reasonable request, subject to approval by this committee and a data use agreement. The complete analysis code, including cohort construction, model fitting, simulation and evaluation scripts, is available at https://github.com/awbene/tabpfn-mi-aki and archived on Zenodo (doi:10.5281/zenodo.25198413). The simulation data can be regenerated with these scripts.

## Acknowledgements

During the preparation of this work the authors used Claude (Anthropic, San Francisco, CA, USA) to assist with writing the analysis code and with drafting and editing the manuscript. After using this tool, the authors reviewed and edited the content as needed and take full responsibility for the content of the published article.

## Author Contributions

N.Z. collected the data and performed the analyses of Cohort A. D.F. managed the data collection of Cohort A from the registry and contributed to writing the manuscript. B.S. initiated the registry underlying Cohort A and contributed to writing the manuscript. W.S. contributed to the literature research and to writing the manuscript. O.R. contributed to writing and proofreading the manuscript. D.P. contributed to the analysis of Cohort B. B.M. conceived the project and contributed to every step of the study and the manuscript. All authors read and approved the final manuscript.

## Consent

Informed consent was waived by the ethics committee of the State of Brandenburg (2026-16-BO-ff) because of the retrospective design and the use of routinely collected data. The ICU databases contain de-identified data collected with a waiver of informed consent by the institutional review boards of the contributing institutions.

