## Supplemental Material for "Tabular Foundation Model versus Conventional Machine Learning for Predicting Acute Kidney Injury after Myocardial Infarction across Training-Set Sizes: A Multicohort and Simulation Study"

Zeiß N, Füller D, Safi W, Sasko B, Ritter O, Patschan D, Marahrens B. Version of $30^{th}$ December 2026.

Contents: Supplementary Methods S1–S5; Supplementary Tables S1–S17; Supplementary Figures S1–S4. The complete analysis code is available at https://github.com/awbene/tabpfn-mi-aki (archived on Zenodo, doi:10.5281/zenodo.25198413). TRIPOD+AI and CODE-EHR checklists are provided as separate files.

#### Supplementary Methods

##### S1. Models and hyperparameters

TabPFN: tabpfn Python package 6.2, model TabPFN-2.5 with the default classifier checkpoint (tabpfn-v2.5-classifier-v2.5_default.ckpt, Hugging Face repository Prior-Labs/tabpfn_2_5), default settings (8 ensemble members, softmax temperature 0.9, automatic preprocessing), run on the GPU. According to the developers, this checkpoint was pre-trained on synthetic data and then fine-tuned on 43 real-world datasets from OpenML and Kaggle; no MIMIC-, eICU- or NWICU-derived data are named among them. As a sensitivity analysis we used the checkpoint trained on synthetic data only (tabpfn-v2.5-classifier-v2.5_default-2.ckpt). The full training set (at most 11,972 patients, in leave-one-database-out validation) was used as context without subsampling; this is within the range for which TabPFN-2.5 was built and evaluated (up to 50,000 samples and 2,000 features). Random seeds: 42 (main), 43 and 44 (sensitivity). Licence: the TabPFN-2.5 weights are released under the non-commercial TABPFN-2.5 License (v1.1), which permits research and evaluation but not production or commercial use without a separate licence; the tabpfn software itself is Apache-2.0-based.

Logistic regression, primary specification (Cohort B and simulation): log transformation of median and first creatinine, BUN and BUN-to-creatinine ratio; standardisation; ridge (L2) penalty selected from 20 values ($C = 10^{-4}$ to $10^2$, log-spaced) by stratified five-fold cross-validation of the log loss (fewer folds if the smaller class had fewer than five patients); refit on all training data. Model complexity was scaled to the number of events by a rule fixed before the analysis: cubic B-splines with four knots at quantiles for all nine continuous predictors (55 parameters) only when the training data contained at least 10 events per parameter (≥550 events), otherwise linear terms (10 parameters). Sensitivity specification (the original one, 'LR fixed'): splines for all continuous predictors at every sample size with a fixed penalty ($C=1$).

Random forest and XGBoost, tuned (primary in Cohort B and the simulation): randomised search on the training data only, three-fold stratified cross-validation, AUC as criterion, refit on the whole training data with the best setting. XGBoost (20 settings): number of trees 200/400/800; maximum depth 2/3/4/6; learning rate 0.02/0.05/0.1; subsample 0.7/0.85/1.0; column subsample 0.6/0.8/1.0; minimum child weight 1/5/20. Random forest (10 settings): number of trees 300/500; maximum depth 6/8/12/16/none; minimum leaf size 1/5/20/50;

features per split $\sqrt{p}$ or 0.5. With very small training sets, the number of cross-validation folds was reduced to the number of events in the smaller class if fewer than three. The settings selected on the full training set are given in Supplementary Table S2. Default settings (sensitivity, fixed before the analysis): random forest with 500 trees, $\sqrt{p}$ features per split and minimum leaf size 10; XGBoost with 300 trees, maximum depth 3, learning rate 0.05, subsample and column subsample 0.8.

Cohort A: logistic regression with linear terms after training-fold median imputation with missing-value indicators and standardisation, ridge penalty selected by inner five-fold cross-validation (log loss); random forest (300 trees, maximum depth 8) after median imputation with missing-value indicators and XGBoost (200 trees, maximum depth 4, learning rate 0.1, native handling of missing values) with fixed settings (primary); TabPFN with native handling of missing values. Sensitivity models: logistic regression with fixed penalty (C=1), random forest and XGBoost tuned with the grids above by inner three-fold cross-validation within each training fold, TabPFN with the synthetic-only checkpoint, and TabPFN and XGBoost after median imputation.

#### S2. Cohort B data extraction

Code lists. Acute MI: any hospital diagnosis with ICD-9-CM code 410.x or ICD-10-CM code I21.x or I22.x. Exclusion for CKD stage 5, end-stage kidney disease or dialysis dependence: ICD-9-CM 585.5, 585.6 or V45.11, ICD-10-CM N18.5, N18.6 or Z99.2, or a diagnosis description containing 'end stage renal', 'ESRD' or 'stage 5 chronic kidney'. Codes were applied to the diagnosis tables as harmonised by reprodICU (commit b60d967); the code lists are also contained in 01*build*cohort_b.py. MI codes in any diagnosis position were included; ICD codes do not distinguish type 1 from type 2 MI. For sensitivity analyses, MI was classified as the primary diagnosis if an MI code had diagnosis priority 1 in reprodICU (first-listed/principal diagnosis), and an admission as surgical if the admission type was surgical, the admitting specialty was a surgical one (including cardiac surgery), the eICU APACHE admission diagnosis was post-operative, or the patient came from the operating or recovery room; NWICU provides none of these fields, so all NWICU patients were classed as non-surgical. No procedure or medication codes were used. Laboratory items were identified by the reprodICU concept mapping (serum or plasma creatinine, BUN, sodium, potassium, chloride, bicarbonate); for NWICU bicarbonate, the raw item 100013 (total $CO_2$) was used. Cohort A used no codes: MI, comorbidities and AKI stage were abstracted from the medical records by physicians.

All laboratory values were taken from the reprodICU harmonised time series (serum or plasma creatinine only) with time relative to ICU admission. Predictors: median of all values within 0–24 h (first value for the first creatinine). For NWICU, bicarbonate (total $CO_2$, itemid 100013, mEq/L) was taken from the raw laboratory table and aligned to ICU admission; values outside 1–200 were discarded. The KDIGO criteria were evaluated for every creatinine value: ratio to the lowest value within 0–24 h, and absolute rise above the lowest value within the preceding 48 hours (including values before the landmark). Stages: 2, ≥2.0 times; 3, ≥3.0 times or ≥4.0 mg/dL with a rise of ≥0.5 mg/dL. After the landmark, patients had a median of 3 creatinine measurements (IQR 1–6); sampling frequency by database is shown in Supplementary Table S6. Sensitivity cohort: patients excluded only because no creatinine was measured after the landmark (after applying all other exclusions, one ICU stay per patient, patients not already in the main cohort; n=4,849) were added with the outcome 'no AKI'; those from the development databases were split 80/20 like the main cohort.

#### S3. Simulation (ADEMP)

Aims: compare the four methods across training-set sizes and prevalences under a known data-generating process resembling Cohort B. Data-generating mechanism (method of our previous study): marginal mean and SD of every predictor estimated on the Cohort B training set; creatinine and BUN log-normal; Gaussian copula with the Pearson correlation of the latent variables; first creatinine = median creatinine × exp($N(0, \sigma^2)$) with $\sigma$ estimated from the data (0.058); BUN-to-creatinine ratio derived; sex Bernoulli (0.619 male). Outcome: logistic model on standardised predictors with the main effects and the significant pairwise interactions (Supplementary Table S6), three random site effects ($N(0, 0.35^2)$) and an intercept calibrated by root finding to the target prevalence. Estimands/performance measures: AUC, PR-AUC, Brier score, calibration intercept and slope, sensitivity and specificity at the training event rate, rMSPE against the true risk, and AUC on the real Cohort B evaluation set. Methods: the four models of S1, re-tuned on every synthetic training set, plus the sensitivity models of S1 and a correctly specified logistic regression (unpenalised, main effects on the original scale and exactly the interactions of the data-generating model; only the random site effects were not modelled) as an upper reference. Each replicate used its own seed.

Second data-generating process (review): the same marginal distributions, but a multivariate t copula with 4 degrees of freedom (heavy tails) and t-distributed noise for the first creatinine; the outcome depended only on threshold (step) effects: median/first creatinine >1.10 (rising creatinine; log-odds 1.1), BUN >30 mg/dL (0.8), bicarbonate <20 mmol/L (0.7), sodium <134 mmol/L (0.5), potassium <3.5 or >5.0 mmol/L (0.5), age ≥75 years (0.6) and median creatinine >1.5 mg/dL (0.6), plus the three random site effects; prevalence 10%; training sets of 100–10,000 patients; 20 replicates. Every model was tested on an in-distribution test set and on a covariate-shifted test set (20,000 patients each) in which latent age, creatinine and BUN were shifted by +0.5 SD with new site effects and the intercept of the training population (true-risk AUC 0.75 in both; AKI prevalence 10% and 13%).

#### S4. Statistical tests

Exact unconditional test for 2×2 tables (Cohort A): Suissa–Shuster test with Pearson's statistic, groups (AKI yes/no) as columns, p-value maximised over a 99.9% Clopper–Pearson interval of the common proportion plus $\gamma=0.001$ (Berger–Boos correction). DeLong test: fast midrank algorithm. Bootstrap: 2,000 percentile resamples of the evaluation patients (1,000 for subgroups and leave-one-database-out).

Cohort A inference: in each of the ten repetitions of five-fold cross-validation every patient is predicted exactly once by a model not trained on that patient. AUC, DeLong 95% CI and the paired DeLong test against TabPFN were therefore computed within each repetition; we report the mean AUC, the median CI limits and the median P value across repetitions together with the range over repetitions. Calibration intercept and slope are medians over repetitions. This avoids treating the average of ten correlated predictions per patient as a single independent test prediction.

#### S5. Paired differences and global explanations

Training-set size: for every subsample, the AUC of TabPFN minus that of each comparator on the same evaluation patients; summarised by mean, 2.5th–97.5th percentiles and the proportion of subsamples with a positive difference. The 'best comparator' at each size was chosen post hoc as the comparator (primary or sensitivity specification) with the highest mean AUC at that size, which favours the comparators. Simulation: per scenario, mean paired difference with Monte Carlo standard error (SD of the paired differences divided by $\sqrt{20}$). Global explanations (Supplementary Figure S4): permutation importance (decrease in evaluation-set AUC, 10 permutations per predictor) and partial dependence (mean predicted risk for 500 evaluation patients with one predictor set to 25 grid values between the 5th and 95th percentiles of the training data; the BUN-to-creatinine ratio was recomputed when creatinine or BUN was varied) for penalised logistic regression, tuned XGBoost and TabPFN trained on the full Cohort B training set.

### Supplementary Tables

**Supplementary Table S1** Cohort B: participant flow

| Step | Patients/ICU stays |
| --- | --- |
| ICU stays in reprodICU | 385,461 |
| ICU stays during a hospital stay with acute MI | 28,927 |
| after excluding MIMIC-III MetaVision/mixed stays (overlap with MIMIC-IV) | 27,015 |
| after excluding age <18 or >100 years | 27,014 |
| after excluding CKD stage 5, end-stage kidney disease or dialysis dependence | 25,420 |
| after excluding stays with a missing predictor in the first 24 h | 23,066 |
| after excluding stays without serum creatinine after the landmark | 16,549 |
| after excluding stays meeting AKI criteria within the first 24 h | 14,683 |
| after excluding implausible creatinine values | 14,681 |
| after keeping the first eligible ICU stay per patient | 12,859 |

Final cohort: MIMIC-III 2,049, MIMIC-IV 4,292, NWICU 887, eICU-CRD 5,631.

**Supplementary Table S2** Hyperparameters selected on the full Cohort B training set

| Model | Selected setting | CV AUC |
| --- | --- | --- |
| Random forest | n_estimators=300; min_samples_leaf=5; max_features=sqrt; max_depth=8 | 0.693 |
| XGBoost | subsample=0.7; n_estimators=400; min_child_weight=5; max_depth=4; learning_rate=0.02; colsample_bytree=1.0 | 0.694 |
| Logistic regression | splines; C=0.298 | — |

**Supplementary Table S3** Cohort A: proportion of missing values by AKI status (variables with >5% missing)

| Variable | Missing, no AKI | Missing, AKI |
| --- | --- | --- |
| Systolic blood pressure, mmHg | 8% | 11% |
| Diastolic blood pressure, mmHg | 8% | 11% |
| Temperature, °C | 19% | 11% |
| Respiratory rate, breaths/min | 38% | 42% |
| Troponin T, ng/l | 8% | 6% |
| LDL cholesterol, mmol/l | 23% | 33% |
| HDL cholesterol, mmol/l | 23% | 32% |
| Total cholesterol, mmol/l | 42% | 44% |
| Lipoprotein(a), nmol/l | 53% | 57% |
| HbA1c, % | 43% | 54% |
| AST, U/l | 29% | 12% |
| ALT, U/l | 29% | 11% |
| GGT, U/l | 45% | 29% |
| Ionised calcium, mmol/l | 30% | 8% |

The number of missing admission variables alone discriminated AKI with an AUC of 0.53 (fewer missing values in patients with AKI).

**Supplementary Table S4** Cohort B: missing predictor values by database before the complete-case exclusion

| Predictor (0–24 h) | MIMIC-III | MIMIC-IV | eICU-CRD | NWICU |
| --- | --- | --- | --- | --- |
| ICU stays before this exclusion | 3,655 | 8,748 | 11,134 | 1,883 |
| Median creatinine | 138 (3.8%) | 223 (2.5%) | 1,353 (12.2%) | 184 (9.8%) |
| First creatinine | 138 (3.8%) | 223 (2.5%) | 1,353 (12.2%) | 184 (9.8%) |
| BUN | 136 (3.7%) | 216 (2.5%) | 1,394 (12.5%) | 185 (9.8%) |
| Sodium | 139 (3.8%) | 188 (2.1%) | 1,391 (12.5%) | 176 (9.3%) |
| Potassium | 95 (2.6%) | 182 (2.1%) | 1,249 (11.2%) | 174 (9.2%) |
| Chloride | 171 (4.7%) | 195 (2.2%) | 1,434 (12.9%) | 185 (9.8%) |
| Bicarbonate | 187 (5.1%) | 224 (2.6%) | 1,578 (14.2%) | 171 (9.1%) |

Stays with any missing predictor were excluded (Supplementary Table S1); age and sex were complete. Counts refer to ICU stays after the preceding exclusions.

**Supplementary Table S5** Cohort B: patients excluded because no creatinine was measured after the landmark, compared with the analysed cohort

| Group | n | Age | Female | Creat. | BUN | ICU LOS | LOS ≤1 d | Death |
| --- | --- | --- | --- | --- | --- | --- | --- | --- |

| | | | | | | | | |
|---|---|---|---|---|---|---|---|---|
| Analysed cohort | 12,859 | 70 | 38.1% | 89 | 7.1 | 2.7 | 8.4% | 11.3% |
| No creatinine after the landmark | 4,849 | 67 | 33.1% | 80 | 5.7 | 1.0 | 48.4% | 9.8% |

Medians (age, years; median creatinine 0–24 h, µmol/L; BUN, mmol/L; ICU length of stay, days) or proportions. Database shares of the excluded patients: MIMIC-III 15%, MIMIC-IV 38%, eICU-CRD 36%, NWICU 12%.

**Supplementary Table S6** Cohort B: creatinine sampling and case mix by database

| Database | n | AKI | Creatinine 0–24 h | Creatinine/day after 24 h | ICU LOS | MI primary | Surgical | Cardiac surgery |
|---|---|---|---|---|---|---|---|---|
| MIMIC-III | 2,049 | 26.3% | 2 (1–2) | 1.18 (1.00–1.50) | 3.4 | 63% | 22% | 14% |
| MIMIC-IV | 4,292 | 29.6% | 2 (2–3) | 1.57 (1.13–2.03) | 3.1 | 48% | 30% | 21% |
| eICU-CRD | 5,631 | 18.8% | 1 (1–2) | 2.38 (1.26–4.00) | 2.0 | 56% | 9% | 7% |
| NWICU | 887 | 19.5% | 1 (1–2) | 1.17 (1.00–1.53) | 2.8 | 95% | 0% | 0% |

Number of creatinine measurements within 0–24 h and per day of ICU observation between 24 h and day 7 (ICU stay capped at 7 days), median (IQR); ICU length of stay in days (median). MI primary: MI code with diagnosis priority 1. NWICU does not record admission type or specialty.

**Supplementary Table S7** Cohort B: classification at cut-offs fixed on the training data (formerly Table 3)

| Model | Cut-off | TP/FP/TN/FN | Sensitivity (95% CI) | Specificity | PPV (95% CI) |
|---|---|---|---|---|---|
| **Development evaluation set** | | | | | |
| Logistic regression | training event rate (0.240) | 357/598/1223/217 | 62.2% (58.2%–66.1%) | 67.2% | 37.4% (34.4%–40.5%) |
| Logistic regression | Youden (training data) (0.235) | 366/617/1204/208 | 63.8% (59.8%–67.6%) | 66.1% | 37.2% (34.3%–40.3%) |
| Random forest | training event rate (0.240) | 373/693/1128/201 | 65.0% (61.0%–68.8%) | 61.9% | 35.0% (32.2%–37.9%) |
| Random forest | Youden (training data) (0.239) | 373/695/1126/201 | 65.0% (61.0%–68.8%) | 61.8% | 34.9% (32.1%–37.8%) |
| XGBoost | training event rate (0.240) | 370/689/1132/204 | 64.5% (60.5%–68.3%) | 62.2% | 34.9% (32.1%–37.9%) |
| XGBoost | Youden (training data) (0.249) | 352/640/1181/222 | 61.3% (57.3%–65.2%) | 64.9% | 35.5% (32.6%–38.5%) |
| TabPFN | training event rate (0.240) | 343/515/1306/231 | 59.8% (55.7%–63.7%) | 71.7% | 40.0% (36.8%–43.3%) |
| TabPFN | Youden (training data) (0.209) | 383/657/1164/191 | 66.7% (62.8%–70.5%) | 63.9% | 36.8% (33.9%–39.8%) |
| **External validation (NWICU)** | | | | | |
| Logistic regression | training event rate (0.240) | 122/228/486/51 | 70.5% (63.3%–76.8%) | 68.1% | 34.9% (30.1%–40.0%) |
| Logistic regression | Youden (training data) (0.235) | 124/235/479/49 | 71.7% (64.5%–77.9%) | 67.1% | 34.5% (29.8%–39.6%) |
| Random forest | training event rate (0.240) | 123/240/474/50 | 71.1% (63.9%–77.3%) | 66.4% | 33.9% (29.2%–38.9%) |
| Random forest | Youden (training data) (0.239) | 123/240/474/50 | 71.1% (63.9%–77.3%) | 66.4% | 33.9% (29.2%–38.9%) |
| XGBoost | training event rate (0.240) | 117/236/478/56 | 67.6% (60.3%–74.2%) | 66.9% | 33.1% (28.4%–38.2%) |
| XGBoost | Youden (training data) (0.249) | 114/221/493/59 | 65.9% (58.6%–72.5%) | 69.0% | 34.0% (29.2%–39.3%) |

| | | | | | |
|---|---|---|---|---|---|
| TabPFN | training event rate (0.240) | 115/172/542/58 | 66.5% (59.1%–73.1%) | 75.9% | 40.1% (34.6%–45.8%) |
| TabPFN | Youden (training data) (0.209) | 124/223/491/49 | 71.7% (64.5%–77.9%) | 68.8% | 35.7% (30.9%–40.9%) |

Event rate: AKI proportion of the training data. Youden: cut-off maximizing sensitivity + specificity − 1 in five-fold cross-validated training predictions. Both cut-offs were fixed before the evaluation data were seen and lay close together (0.21–0.25). 95% CI by the Wilson method.

#### **Supplementary Table S8** Primary and sensitivity model specifications

| Model | AUC (95% CI) | Intercept | Slope | TabPFN − model; P |
|---|---|---|---|---|
| **Cohort A (n=293), 10 × 5-fold cross-validation** | | | | |
| Logistic regression | 0.752 (0.691–0.821) | +0.01 | 0.62 | +0.033; P 0.108 |
| Random forest | 0.773 (0.714–0.831) | −0.02 | 1.19 | +0.013; P 0.340 |
| XGBoost | 0.749 (0.689–0.818) | +0.57 | 0.35 | +0.036; P 0.083 |
| TabPFN | 0.785 (0.726–0.844) | +0.09 | 0.87 | |
| Spline LR, fixed penalty | 0.730 (0.658–0.802) | −0.00 | 0.26 | +0.056; P 0.057 |
| Random forest, tuned | 0.769 (0.710–0.828) | +0.01 | 1.55 | +0.016; P 0.273 |
| XGBoost, tuned | 0.750 (0.686–0.814) | +0.15 | 0.59 | +0.035; P 0.068 |
| TabPFN, synthetic-only checkpoint | 0.785 (0.725–0.843) | +0.08 | 0.85 | +0.000; P 0.738 |
| TabPFN, median imputation | 0.776 (0.716–0.833) | +0.09 | 0.87 | +0.010; P 0.189 |
| XGBoost, median imputation | 0.723 (0.654–0.785) | +0.58 | 0.30 | +0.062; P 0.002 |
| **Cohort B evaluation set (n=2,395)** | | | | |
| Logistic regression | 0.700 (0.676–0.724) | −0.02 | 0.95 | +0.018; P 0.003 |
| Random forest | 0.676 (0.653–0.701) | −0.03 | 0.93 | +0.042; P <0.001 |
| XGBoost | 0.688 (0.665–0.711) | −0.03 | 0.89 | +0.030; P <0.001 |
| TabPFN | 0.718 (0.696–0.742) | +0.08 | 0.91 | |
| Spline LR, fixed penalty | 0.700 (0.676–0.723) | −0.02 | 0.93 | +0.018; P 0.003 |
| Random forest, default settings | 0.675 (0.651–0.700) | −0.05 | 0.84 | +0.044; P <0.001 |
| XGBoost, default settings | 0.688 (0.665–0.712) | −0.02 | 0.88 | +0.030; P <0.001 |
| TabPFN, synthetic-only checkpoint | 0.718 (0.696–0.742) | +0.08 | 0.91 | −0.000; P 0.775 |
| **Cohort B external validation, NWICU (n=887)** | | | | |
| Logistic regression | 0.744 (0.700–0.786) | −0.29 | 1.12 | +0.033; P 0.003 |
| Random forest | 0.743 (0.703–0.781) | −0.27 | 1.18 | +0.035; P <0.001 |
| XGBoost | 0.742 (0.701–0.781) | −0.24 | 1.10 | +0.036; P <0.001 |
| TabPFN | 0.777 (0.737–0.814) | −0.12 | 1.17 | |
| Spline LR, fixed penalty | 0.745 (0.701–0.788) | −0.30 | 1.12 | +0.032; P 0.004 |
| Random forest, default settings | 0.744 (0.705–0.783) | −0.25 | 1.10 | +0.033; P <0.001 |
| XGBoost, default settings | 0.746 (0.705–0.784) | −0.24 | 1.12 | +0.032; P 0.002 |
| TabPFN, synthetic-only checkpoint | 0.777 (0.737–0.813) | −0.12 | 1.17 | +0.001; P 0.646 |

| | | | | |
|---|---|---|---|---|
| **Leave-one-database-out: MIMIC-III left out** | | | | |
| Spline LR, fixed penalty | 0.696 (0.669–0.722) | +0.24 | 1.00 | +0.012; P 0.119 |
| Random forest, default settings | 0.677 (0.648–0.705) | +0.18 | 0.89 | +0.031; P <0.001 |
| XGBoost, default settings | 0.685 (0.658–0.711) | +0.20 | 0.95 | +0.023; P 0.002 |
| TabPFN, synthetic-only checkpoint | 0.710 (0.682–0.736) | +0.30 | 0.94 | +0.001; P 0.047 |
| **Leave-one-database-out: MIMIC-IV left out** | | | | |
| Spline LR, fixed penalty | 0.659 (0.643–0.676) | +0.34 | 0.66 | +0.014; P 0.010 |
| Random forest, default settings | 0.637 (0.619–0.654) | +0.28 | 0.65 | +0.036; P <0.001 |
| XGBoost, default settings | 0.642 (0.624–0.658) | +0.28 | 0.64 | +0.032; P <0.001 |
| TabPFN, synthetic-only checkpoint | 0.673 (0.654–0.688) | +0.34 | 0.72 | −0.001; P 0.286 |
| **Leave-one-database-out: eICU-CRD left out** | | | | |
| Spline LR, fixed penalty | 0.714 (0.697–0.732) | −0.42 | 1.15 | +0.017; P <0.001 |
| Random forest, default settings | 0.705 (0.688–0.723) | −0.36 | 1.05 | +0.025; P <0.001 |
| XGBoost, default settings | 0.705 (0.689–0.723) | −0.35 | 1.01 | +0.025; P <0.001 |
| TabPFN, synthetic-only checkpoint | 0.730 (0.713–0.746) | −0.22 | 1.01 | −0.000; P 0.489 |
| **Leave-one-database-out: NWICU left out** | | | | |
| Spline LR, fixed penalty | 0.749 (0.704–0.790) | −0.29 | 1.15 | +0.030; P 0.008 |
| Random forest, default settings | 0.744 (0.703–0.782) | −0.25 | 1.12 | +0.035; P 0.001 |
| XGBoost, default settings | 0.747 (0.705–0.786) | −0.24 | 1.16 | +0.032; P 0.002 |
| TabPFN, synthetic-only checkpoint | 0.778 (0.738–0.814) | −0.12 | 1.19 | −0.001; P 0.447 |

Cohort A: mean AUC over repetitions with median DeLong CI; difference and median DeLong P over repetitions. Cohort B: bootstrap CI; DeLong test. Leave-one-database-out: sensitivity specifications only (primary models in Table 4); for the synthetic-only TabPFN checkpoint the column gives its AUC minus that of the default checkpoint.

**Supplementary Table S9** Cohort B: mean AUC (upper value) and median calibration slope (lower value) by training-set size for all model specifications

| Training n | LR | LR fixed | RF tuned | RF default | XGB tuned | XGB default | TabPFN | TabPFN synth. |
|---|---|---|---|---|---|---|---|---|
| **Evaluation set** | | | | | | | | |
| 100 | 0.637<br>0.95 | 0.577<br>0.09 | 0.623<br>0.73 | 0.632<br>0.71 | 0.602<br>0.38 | 0.591<br>0.16 | 0.647<br>0.92 | 0.644<br>1.01 |
| 250 | 0.655<br>0.99 | 0.618<br>0.22 | 0.647<br>0.84 | 0.646<br>0.71 | 0.625<br>0.40 | 0.611<br>0.25 | 0.680<br>0.92 | 0.677<br>0.91 |
| 500 | 0.663<br>1.02 | 0.636<br>0.34 | 0.659<br>0.99 | 0.656<br>0.79 | 0.646<br>0.67 | 0.623<br>0.33 | 0.684<br>0.99 | 0.681<br>0.96 |
| 1,000 | 0.678<br>0.87 | 0.673<br>0.61 | 0.665<br>0.89 | 0.663<br>0.75 | 0.660<br>0.76 | 0.648<br>0.47 | 0.701<br>0.91 | 0.700<br>0.90 |
| 2,000 | 0.685<br>0.90 | 0.687<br>0.76 | 0.668<br>0.85 | 0.665<br>0.76 | 0.670<br>0.90 | 0.661<br>0.62 | 0.708<br>0.90 | 0.707<br>0.89 |
| 5,000 | 0.694<br>0.93 | 0.695<br>0.89 | 0.674<br>0.90 | 0.670<br>0.82 | 0.679<br>0.94 | 0.677<br>0.78 | 0.715<br>0.90 | 0.714<br>0.90 |

| | | | | | | | | |
|---|---|---|---|---|---|---|---|---|
| 9,577 | 0.700<br>0.95 | 0.700<br>0.93 | 0.676<br>0.93 | 0.675<br>0.84 | 0.688<br>0.89 | 0.688<br>0.88 | 0.718<br>0.91 | 0.718<br>0.91 |
| **External validation (NWICU)** | | | | | | | | |
| 100 | 0.690<br>1.39 | 0.585<br>0.13 | 0.677<br>1.08 | 0.691<br>1.11 | 0.640<br>0.46 | 0.616<br>0.23 | 0.697<br>1.23 | 0.692<br>1.21 |
| 250 | 0.702<br>1.39 | 0.634<br>0.27 | 0.706<br>1.29 | 0.703<br>0.99 | 0.662<br>0.60 | 0.645<br>0.31 | 0.733<br>1.23 | 0.730<br>1.19 |
| 500 | 0.709<br>1.25 | 0.658<br>0.37 | 0.716<br>1.38 | 0.704<br>1.01 | 0.682<br>0.81 | 0.652<br>0.43 | 0.731<br>1.24 | 0.728<br>1.22 |
| 1,000 | 0.720<br>1.05 | 0.706<br>0.69 | 0.727<br>1.25 | 0.723<br>1.04 | 0.712<br>0.97 | 0.688<br>0.62 | 0.756<br>1.16 | 0.753<br>1.12 |
| 2,000 | 0.726<br>1.14 | 0.721<br>0.90 | 0.728<br>1.13 | 0.725<br>1.01 | 0.722<br>1.14 | 0.703<br>0.76 | 0.762<br>1.15 | 0.762<br>1.14 |
| 5,000 | 0.737<br>1.09 | 0.740<br>1.06 | 0.737<br>1.18 | 0.734<br>1.07 | 0.732<br>1.14 | 0.727<br>0.97 | 0.774<br>1.19 | 0.774<br>1.18 |
| 9,577 | 0.744<br>1.12 | 0.745<br>1.12 | 0.743<br>1.18 | 0.744<br>1.10 | 0.742<br>1.10 | 0.746<br>1.12 | 0.777<br>1.17 | 0.777<br>1.17 |

20 subsamples per size; the last row of each block is the full training set (one fit). LR, penalised logistic regression with cross-validated penalty and event-scaled complexity (primary); LR fixed, splines with fixed penalty C=1; XGB, XGBoost; TabPFN synth., synthetic-only checkpoint.

**Supplementary Table S10** Cohort B: paired AUC differences (TabPFN minus comparator) across the 20 subsamples per training-set size

| Training n | vs LR | vs RF | vs XGBoost | vs best comparator | Best comparator |
|---|---|---|---|---|---|
| **Evaluation set** | | | | | |
| 100 | +0.010 (−0.033 to +0.041); 65% | +0.024 (−0.020 to +0.112); 70% | +0.045 (−0.001 to +0.122); 95% | +0.010 (−0.033 to +0.041); 65% | Logistic regression |
| 250 | +0.024 (−0.006 to +0.055); 85% | +0.033 (+0.007 to +0.053); 100% | +0.055 (+0.019 to +0.088); 100% | +0.024 (−0.006 to +0.055); 85% | Logistic regression |
| 500 | +0.021 (−0.001 to +0.047); 90% | +0.025 (+0.005 to +0.057); 95% | +0.038 (+0.016 to +0.073); 100% | +0.021 (−0.001 to +0.047); 90% | Logistic regression |
| 1,000 | +0.023 (+0.014 to +0.035); 100% | +0.036 (+0.020 to +0.048); 100% | +0.041 (+0.022 to +0.081); 100% | +0.023 (+0.014 to +0.035); 100% | Logistic regression |
| 2,000 | +0.023 (+0.013 to +0.030); 100% | +0.040 (+0.034 to +0.051); 100% | +0.038 (+0.027 to +0.049); 100% | +0.021 (+0.010 to +0.033); 100% | Spline LR, fixed penalty |
| 5,000 | +0.020 (+0.016 to +0.030); 100% | +0.041 (+0.037 to +0.045); 100% | +0.036 (+0.029 to +0.043); 100% | +0.019 (+0.015 to +0.027); 100% | Spline LR, fixed penalty |
| **External validation (NWICU)** | | | | | |
| 100 | +0.008 (−0.048 to +0.051); 65% | +0.020 (−0.050 to +0.149); 70% | +0.058 (−0.000 to +0.163); 95% | +0.007 (−0.063 to +0.066); 70% | Random forest, default settings |
| 250 | +0.031 (+0.007 to +0.071); 100% | +0.027 (−0.012 to +0.067); 90% | +0.071 (+0.020 to +0.121); 100% | +0.027 (−0.012 to +0.067); 90% | Random forest |
| 500 | +0.022 (−0.021 to +0.071); 90% | +0.015 (−0.021 to +0.051); 80% | +0.049 (+0.007 to +0.101); 100% | +0.015 (−0.021 to +0.051); 80% | Random forest |
| 1,000 | +0.036 (+0.022 to +0.056); | +0.029 (+0.012 to +0.044); | +0.043 (+0.026 to +0.061); | +0.029 (+0.012 to +0.044); | Random forest |

| | | | | | |
|---|---|---|---|---|---|
| | 100% | 100% | 100% | 100% | |
| 2,000 | +0.036 (+0.024 to +0.051); 100% | +0.034 (+0.022 to +0.047); 100% | +0.040 (+0.020 to +0.058); 100% | +0.034 (+0.022 to +0.047); 100% | Random forest |
| 5,000 | +0.037 (+0.026 to +0.047); 100% | +0.037 (+0.029 to +0.043); 100% | +0.042 (+0.031 to +0.052); 100% | +0.034 (+0.026 to +0.041); 100% | Spline LR, fixed penalty |

Mean (2.5th to 97.5th percentile of the 20 paired differences); proportion of subsamples in which TabPFN had the higher AUC. Best comparator: the comparator specification with the highest mean AUC at that size, chosen post hoc (favours the comparators). Distribution shown in Supplementary Figure S3.

#### **Supplementary Table S11** Cohort B: sensitivity analyses of cohort selection, outcome and predictor set

| Model | AUC | Slope | Intercept | TabPFN − model; P |
|---|---|---|---|---|
| **No post-landmark creatinine counted as no AKI — evaluation set (n=3,254; AKI 574)** | | | | |
| Logistic regression | 0.715 | 1.01 | −0.02 | +0.018; P 0.001 |
| Random forest | 0.702 | 1.01 | −0.02 | +0.032; P <0.001 |
| XGBoost | 0.711 | 0.97 | −0.02 | +0.023; P <0.001 |
| TabPFN | 0.734 | 0.95 | +0.11 | |
| **No post-landmark creatinine counted as no AKI — NWICU (n=1,445; AKI 173)** | | | | |
| Logistic regression | 0.769 | 1.20 | −0.47 | +0.038; P <0.001 |
| Random forest | 0.776 | 1.25 | −0.43 | +0.031; P <0.001 |
| XGBoost | 0.777 | 1.18 | −0.40 | +0.030; P <0.001 |
| TabPFN | 0.807 | 1.25 | −0.25 | |
| **MI as primary diagnosis — evaluation set (n=1,304; AKI 301)** | | | | |
| Logistic regression | 0.720 | 0.91 | +0.01 | +0.013; P 0.116 |
| Random forest | 0.691 | 0.83 | +0.01 | +0.043; P <0.001 |
| XGBoost | 0.698 | 0.81 | −0.00 | +0.036; P <0.001 |
| TabPFN | 0.733 | 0.87 | +0.13 | |
| **MI as primary diagnosis — NWICU (n=839; AKI 167)** | | | | |
| Logistic regression | 0.726 | 0.81 | −0.29 | +0.040; P <0.001 |
| Random forest | 0.725 | 0.94 | −0.28 | +0.041; P <0.001 |
| XGBoost | 0.710 | 0.85 | −0.25 | +0.056; P <0.001 |
| TabPFN | 0.766 | 1.00 | −0.11 | |
| **Non-surgical admissions — evaluation set (n=1,941; AKI 423)** | | | | |
| Logistic regression | 0.686 | 0.80 | −0.06 | +0.018; P 0.005 |
| Random forest | 0.675 | 0.86 | −0.07 | +0.029; P <0.001 |
| XGBoost | 0.675 | 0.83 | −0.06 | +0.029; P <0.001 |
| TabPFN | 0.704 | 0.80 | +0.04 | |

| | | | | |
|---|---|---|---|---|
| **Non-surgical admissions — NWICU (n=887; AKI 173)** | | | | |
| Logistic regression | 0.747 | 1.06 | −0.15 | +0.030; P 0.004 |
| Random forest | 0.738 | 1.10 | −0.16 | +0.039; P <0.001 |
| XGBoost | 0.735 | 1.08 | −0.14 | +0.042; P <0.001 |
| TabPFN | 0.777 | 1.11 | −0.01 | |
| **MI as primary diagnosis, non-surgical — evaluation set (n=1,042; AKI 209)** | | | | |
| Logistic regression | 0.702 | 0.86 | +0.00 | +0.022; P 0.008 |
| Random forest | 0.692 | 0.78 | −0.02 | +0.032; P <0.001 |
| XGBoost | 0.688 | 0.73 | −0.03 | +0.036; P <0.001 |
| TabPFN | 0.724 | 0.79 | +0.11 | |
| **MI as primary diagnosis, non-surgical — NWICU (n=839; AKI 167)** | | | | |
| Logistic regression | 0.730 | 0.90 | −0.10 | +0.038; P <0.001 |
| Random forest | 0.738 | 0.95 | −0.13 | +0.031; P <0.001 |
| XGBoost | 0.720 | 0.83 | −0.11 | +0.049; P <0.001 |
| TabPFN | 0.769 | 0.95 | +0.03 | |
| **Creatinine predictors only — evaluation set (n=2,395; AKI 574)** | | | | |
| Logistic regression | 0.677 | 0.91 | −0.02 | +0.019; P 0.009 |
| Random forest | 0.682 | 0.95 | −0.02 | +0.014; P 0.034 |
| XGBoost | 0.676 | 0.85 | −0.02 | +0.019; P 0.002 |
| TabPFN | 0.695 | 0.84 | +0.09 | |
| **Creatinine predictors only — NWICU (n=887; AKI 173)** | | | | |
| Logistic regression | 0.730 | 1.12 | −0.34 | +0.036; P 0.003 |
| Random forest | 0.732 | 1.12 | −0.23 | +0.034; P <0.001 |
| XGBoost | 0.742 | 1.12 | −0.23 | +0.024; P 0.011 |
| TabPFN | 0.766 | 1.18 | −0.17 | |
| **Without creatinine predictors — evaluation set (n=2,395; AKI 574)** | | | | |
| Logistic regression | 0.653 | 0.97 | −0.01 | +0.022; P 0.002 |
| Random forest | 0.658 | 0.98 | −0.03 | +0.017; P <0.001 |
| XGBoost | 0.664 | 0.94 | −0.03 | +0.010; P 0.002 |
| TabPFN | 0.675 | 0.89 | +0.10 | |
| **Without creatinine predictors — NWICU (n=887; AKI 173)** | | | | |
| Logistic regression | 0.706 | 1.40 | −0.18 | +0.011; P 0.328 |
| Random forest | 0.719 | 1.37 | −0.21 | −0.002; P 0.711 |
| XGBoost | 0.714 | 1.26 | −0.20 | +0.003; P 0.656 |

| | | | | |
|---|---|---|---|---|
| TabPFN | 0.717 | 1.12 | −0.06 | |
| **AKI onset >48 h after ICU admission (earlier AKI excluded) — evaluation set (n=2,074; AKI 253)** | | | | |
| Logistic regression | 0.630 | 0.58 | −0.81 | +0.013; P 0.175 |
| Random forest | 0.616 | 0.62 | −0.83 | +0.026; P 0.004 |
| XGBoost | 0.622 | 0.57 | −0.83 | +0.020; P 0.021 |
| TabPFN | 0.642 | 0.57 | −0.70 | |
| **AKI onset >48 h after ICU admission (earlier AKI excluded) — NWICU (n=792; AKI 78)** | | | | |
| Logistic regression | 0.697 | 0.86 | −1.07 | +0.045; P 0.024 |
| Random forest | 0.713 | 1.00 | −1.05 | +0.029; P 0.029 |
| XGBoost | 0.714 | 0.95 | −1.03 | +0.028; P 0.060 |
| TabPFN | 0.741 | 0.97 | −0.89 | |
| **AKI stage 2–3 (stage 1 excluded) — evaluation set (n=1,952; AKI 131)** | | | | |
| Logistic regression | 0.762 | 1.27 | −1.55 | +0.005; P 0.614 |
| Random forest | 0.727 | 1.32 | −1.55 | +0.040; P <0.001 |
| XGBoost | 0.746 | 1.26 | −1.56 | +0.021; P 0.039 |
| TabPFN | 0.767 | 1.19 | −1.46 | |
| **AKI stage 2–3 (stage 1 excluded) — NWICU (n=744; AKI 30)** | | | | |
| Logistic regression | 0.764 | 1.10 | −2.08 | +0.038; P 0.098 |
| Random forest | 0.780 | 1.39 | −2.04 | +0.022; P 0.340 |
| XGBoost | 0.777 | 1.30 | −2.01 | +0.025; P 0.245 |
| TabPFN | 0.802 | 1.33 | −1.89 | |

Selection analyses (no creatinine after the landmark counted as no AKI; MI as primary diagnosis; non-surgical admissions; both) and predictor-set analyses (creatinine only; without creatinine variables) refitted all models on the corresponding training data. Outcome analyses (AKI onset >48 h after ICU admission, i.e. >24 h after the landmark, with earlier AKI excluded; AKI stage 2–3 with stage 1 excluded) re-evaluated the main models. P, DeLong test.

#### **Supplementary Table S12** Cohort B: AUC (95% CI) by subgroup

| Subgroup | n | AKI | LR | RF | XGBoost | TabPFN |
|---|---|---|---|---|---|---|
| **Development evaluation set** | | | | | | |
| Female | 933 | 220 | 0.656 (0.614–0.695) | 0.616 (0.570–0.659) | 0.633 (0.586–0.673) | 0.678 (0.636–0.718) |
| Male | 1,462 | 354 | 0.727 (0.696–0.754) | 0.709 (0.678–0.739) | 0.719 (0.689–0.747) | 0.741 (0.713–0.769) |
| Age <65 years | 846 | 162 | 0.761 (0.721–0.804) | 0.745 (0.704–0.790) | 0.750 (0.708–0.793) | 0.783 (0.744–0.820) |
| Age ≥65 years | 1,549 | 412 | 0.658 (0.627–0.690) | 0.626 (0.596–0.658) | 0.642 (0.610–0.674) | 0.674 (0.641–0.706) |

| | | | | | | |
| --- | --- | --- | --- | --- | --- | --- |
| MIMIC-III | 410 | 108 | 0.710 (0.650–0.767) | 0.686 (0.629–0.741) | 0.680 (0.621–0.736) | 0.720 (0.662–0.776) |
| MIMIC-IV | 858 | 254 | 0.678 (0.639–0.714) | 0.639 (0.602–0.677) | 0.656 (0.620–0.693) | 0.693 (0.655–0.727) |
| eICU-CRD | 1,127 | 212 | 0.706 (0.669–0.745) | 0.686 (0.648–0.725) | 0.700 (0.663–0.735) | 0.721 (0.684–0.758) |
| **External validation (NWICU)** | | | | | | |
| Female | 318 | 66 | 0.745 (0.675–0.807) | 0.728 (0.664–0.787) | 0.721 (0.655–0.783) | 0.762 (0.698–0.820) |
| Male | 569 | 107 | 0.742 (0.682–0.796) | 0.748 (0.696–0.797) | 0.752 (0.700–0.801) | 0.784 (0.736–0.831) |
| Age <65 years | 381 | 54 | 0.766 (0.685–0.843) | 0.768 (0.697–0.831) | 0.766 (0.693–0.832) | 0.810 (0.743–0.867) |
| Age ≥65 years | 506 | 119 | 0.708 (0.651–0.762) | 0.704 (0.657–0.753) | 0.702 (0.653–0.752) | 0.738 (0.688–0.784) |

**Supplementary Table S13** TabPFN with different random seeds (full Cohort B training set)

| Test set | Seed | AUC | Calibration slope |
| --- | --- | --- | --- |
| Development evaluation set | 42 | 0.718 | 0.91 |
| Development evaluation set | 43 | 0.718 | 0.92 |
| Development evaluation set | 44 | 0.718 | 0.91 |
| External validation (NWICU) | 42 | 0.777 | 1.17 |
| External validation (NWICU) | 43 | 0.776 | 1.18 |
| External validation (NWICU) | 44 | 0.778 | 1.17 |

**Supplementary Table S14** Simulation: outcome model estimated on the Cohort B training set

| Term | Coefficient (standardised) | P (single addition) | In simulation |
| --- | --- | --- | --- |
| bicarbonate × baseline_creatinine | +0.128 | 1.08e-08 | yes |
| bicarbonate × bun | +0.090 | 0.000146 | yes |
| age × baseline_creatinine | −0.146 | 3.91e-07 | yes |
| age × bicarbonate | +0.059 | 0.0314 | yes |
| potassium × bicarbonate | −0.016 | 0.462 | no |
| chloride × bicarbonate | −0.048 | 0.0106 | yes |
| bun_creat_ratio × bicarbonate | +0.042 | 0.12 | no |
| sodium × chloride | −0.005 | 0.745 | no |
| age × bun | −0.172 | 4.21e-07 | yes |
| baseline_creatinine × bun | −0.115 | 6.49e-08 | yes |

| | |
|---|---|
| Main effect: age | +0.185 |
| Main effect: sex | −0.020 |
| Main effect: baseline_creatinine | +3.113 |
| Main effect: admit_creatinine | −2.665 |
| Main effect: bun | +0.233 |
| Main effect: bun_creat_ratio | −0.196 |
| Main effect: sodium | +0.014 |
| Main effect: potassium | +0.052 |
| Main effect: chloride | −0.084 |
| Main effect: bicarbonate | −0.236 |

Interaction coefficients in the first column are from single-addition tests; the simulation used the joint model with all significant interactions. Real evaluation-set AUC of the additive model 0.681, with interactions 0.692. The large opposite coefficients of median and first creatinine show that the outcome model largely encodes the creatinine trend within the first 24 hours.

#### **Supplementary Table S15** Simulation: performance measures by scenario and model

| Model | AUC (MCSE) | Slope | Brier | rMSPE | Sens. | AUC real |
|---|---|---|---|---|---|---|
| **5%, n=100 (true-risk AUC 0.721)** | | | | | | |
| Logistic regression | 0.625 (0.014) | 1.70 | 0.0482 | 0.054 | 57.7% | 0.603 |
| Spline LR, fixed penalty | 0.549 (0.013) | 0.05 | 0.0622 | 0.125 | 26.9% | 0.532 |
| Random forest | 0.589 (0.016) | 0.44 | 0.0489 | 0.059 | 51.4% | 0.576 |
| Random forest, default settings | 0.611 (0.012) | 0.44 | 0.0481 | 0.053 | 57.2% | 0.594 |
| XGBoost | 0.559 (0.013) | 0.19 | 0.0512 | 0.073 | 39.7% | 0.542 |
| XGBoost, default settings | 0.575 (0.011) | 0.19 | 0.0525 | 0.083 | 35.6% | 0.560 |
| TabPFN | 0.611 (0.013) | 0.76 | 0.0481 | 0.053 | 54.6% | 0.600 |
| TabPFN, synthetic-only checkpoint | 0.604 (0.015) | 0.72 | 0.0482 | 0.054 | 57.7% | 0.591 |
| Correctly specified LR | 0.500 (0.013) | 0.01 | 0.1105 | 0.247 | 18.7% | 0.517 |
| **5%, n=250 (true-risk AUC 0.723)** | | | | | | |
| Logistic regression | 0.650 (0.007) | 1.35 | 0.0480 | 0.050 | 57.8% | 0.622 |
| Spline LR, fixed penalty | 0.582 (0.008) | 0.13 | 0.0574 | 0.109 | 35.4% | 0.554 |
| Random forest | 0.642 (0.006) | 0.68 | 0.0478 | 0.049 | 61.2% | 0.617 |
| Random forest, default settings | 0.634 (0.006) | 0.45 | 0.0480 | 0.051 | 58.8% | 0.609 |
| XGBoost | 0.595 (0.009) | 0.23 | 0.0519 | 0.080 | 29.6% | 0.582 |
| XGBoost, default settings | 0.590 (0.008) | 0.20 | 0.0522 | 0.082 | 22.2% | 0.577 |
| TabPFN | 0.646 (0.010) | 0.77 | 0.0476 | 0.047 | 45.8% | 0.631 |
| TabPFN, synthetic-only checkpoint | 0.644 (0.011) | 0.79 | 0.0477 | 0.048 | 46.0% | 0.626 |
| Correctly specified LR | 0.596 (0.008) | 0.13 | 0.0580 | 0.108 | 37.3% | 0.583 |

| | | | | | | |
|---|---|---|---|---|---|---|
| **5%, n=500 (true-risk AUC 0.714)** | | | | | | |
| Logistic regression | 0.659 (0.003) | 0.89 | 0.0474 | 0.044 | 60.5% | 0.637 |
| Spline LR, fixed penalty | 0.597 (0.005) | 0.18 | 0.0531 | 0.086 | 40.9% | 0.568 |
| Random forest | 0.635 (0.004) | 0.56 | 0.0487 | 0.055 | 55.4% | 0.618 |
| Random forest, default settings | 0.635 (0.004) | 0.48 | 0.0480 | 0.050 | 55.6% | 0.617 |
| XGBoost | 0.603 (0.007) | 0.32 | 0.0503 | 0.068 | 35.8% | 0.583 |
| XGBoost, default settings | 0.594 (0.005) | 0.19 | 0.0518 | 0.079 | 23.4% | 0.581 |
| TabPFN | 0.664 (0.004) | 0.85 | 0.0474 | 0.044 | 43.8% | 0.648 |
| TabPFN, synthetic-only checkpoint | 0.664 (0.004) | 0.85 | 0.0474 | 0.044 | 43.8% | 0.646 |
| Correctly specified LR | 0.629 (0.005) | 0.32 | 0.0513 | 0.076 | 45.5% | 0.607 |
| **5%, n=1,000 (true-risk AUC 0.723)** | | | | | | |
| Logistic regression | 0.674 (0.004) | 0.92 | 0.0466 | 0.040 | 62.9% | 0.655 |
| Spline LR, fixed penalty | 0.626 (0.006) | 0.35 | 0.0483 | 0.057 | 50.5% | 0.599 |
| Random forest | 0.654 (0.006) | 0.75 | 0.0472 | 0.046 | 60.0% | 0.633 |
| Random forest, default settings | 0.640 (0.005) | 0.55 | 0.0472 | 0.047 | 58.2% | 0.624 |
| XGBoost | 0.626 (0.009) | 0.54 | 0.0483 | 0.057 | 45.8% | 0.603 |
| XGBoost, default settings | 0.604 (0.006) | 0.26 | 0.0497 | 0.069 | 31.2% | 0.585 |
| TabPFN | 0.682 (0.003) | 0.94 | 0.0466 | 0.039 | 44.3% | 0.668 |
| TabPFN, synthetic-only checkpoint | 0.684 (0.003) | 0.96 | 0.0465 | 0.038 | 45.5% | 0.667 |
| Correctly specified LR | 0.658 (0.006) | 0.56 | 0.0474 | 0.048 | 53.1% | 0.641 |
| **5%, n=2,000 (true-risk AUC 0.720)** | | | | | | |
| Logistic regression | 0.685 (0.002) | 0.83 | 0.0462 | 0.035 | 61.4% | 0.670 |
| Spline LR, fixed penalty | 0.656 (0.004) | 0.57 | 0.0470 | 0.045 | 53.2% | 0.629 |
| Random forest | 0.660 (0.003) | 0.73 | 0.0467 | 0.041 | 57.8% | 0.640 |
| Random forest, default settings | 0.649 (0.003) | 0.58 | 0.0469 | 0.045 | 57.1% | 0.632 |
| XGBoost | 0.653 (0.005) | 0.71 | 0.0472 | 0.046 | 53.0% | 0.633 |
| XGBoost, default settings | 0.628 (0.004) | 0.38 | 0.0487 | 0.060 | 40.8% | 0.611 |
| TabPFN | 0.688 (0.002) | 0.87 | 0.0461 | 0.033 | 42.8% | 0.672 |
| TabPFN, synthetic-only checkpoint | 0.687 (0.002) | 0.88 | 0.0461 | 0.032 | 43.1% | 0.669 |
| Correctly specified LR | 0.684 (0.003) | 0.74 | 0.0463 | 0.035 | 56.5% | 0.667 |
| **5%, n=5,000 (true-risk AUC 0.721)** | | | | | | |
| Logistic regression | 0.694 (0.002) | 0.95 | 0.0459 | 0.031 | 63.2% | 0.680 |
| Spline LR, fixed penalty | 0.677 (0.002) | 0.80 | 0.0461 | 0.033 | 57.3% | 0.647 |
| Random forest | 0.677 (0.002) | 0.85 | 0.0464 | 0.038 | 59.8% | 0.654 |
| Random forest, default settings | 0.661 (0.003) | 0.65 | 0.0466 | 0.042 | 60.4% | 0.639 |
| XGBoost | 0.675 (0.002) | 0.86 | 0.0464 | 0.038 | 58.9% | 0.652 |
| XGBoost, default settings | 0.655 (0.002) | 0.58 | 0.0472 | 0.048 | 52.2% | 0.632 |
| TabPFN | 0.697 (0.002) | 0.95 | 0.0458 | 0.029 | 44.4% | 0.684 |
| TabPFN, synthetic-only checkpoint | 0.696 (0.002) | 0.97 | 0.0458 | 0.029 | 44.6% | 0.681 |
| Correctly specified LR | 0.699 (0.002) | 0.91 | 0.0455 | 0.024 | 59.8% | 0.683 |

| | | | | | | |
|---|---|---|---|---|---|---|
| **5%, n=10,000 (true-risk AUC 0.725)** | | | | | | |
| Logistic regression | 0.698 (0.002) | 0.97 | 0.0455 | 0.031 | 63.3% | 0.682 |
| Spline LR, fixed penalty | 0.692 (0.002) | 0.90 | 0.0454 | 0.029 | 58.4% | 0.667 |
| Random forest | 0.683 (0.002) | 0.92 | 0.0459 | 0.036 | 59.5% | 0.660 |
| Random forest, default settings | 0.668 (0.003) | 0.73 | 0.0462 | 0.040 | 60.5% | 0.643 |
| XGBoost | 0.684 (0.002) | 0.93 | 0.0459 | 0.037 | 59.8% | 0.659 |
| XGBoost, default settings | 0.671 (0.002) | 0.73 | 0.0463 | 0.041 | 56.9% | 0.645 |
| TabPFN | 0.702 (0.002) | 0.92 | 0.0453 | 0.028 | 42.7% | 0.685 |
| TabPFN, synthetic-only checkpoint | 0.701 (0.002) | 0.94 | 0.0453 | 0.028 | 43.2% | 0.683 |
| Correctly specified LR | 0.706 (0.002) | 0.97 | 0.0450 | 0.020 | 60.5% | 0.685 |
| **10%, n=100 (true-risk AUC 0.713)** | | | | | | |
| Logistic regression | 0.650 (0.004) | 6.62 | 0.0902 | 0.083 | 65.2% | 0.633 |
| Spline LR, fixed penalty | 0.564 (0.008) | 0.10 | 0.1170 | 0.182 | 36.1% | 0.553 |
| Random forest | 0.601 (0.011) | 0.73 | 0.0914 | 0.089 | 53.1% | 0.603 |
| Random forest, default settings | 0.626 (0.004) | 0.75 | 0.0897 | 0.079 | 61.8% | 0.618 |
| XGBoost | 0.555 (0.009) | 0.14 | 0.1021 | 0.132 | 39.4% | 0.555 |
| XGBoost, default settings | 0.578 (0.006) | 0.18 | 0.1029 | 0.137 | 28.1% | 0.575 |
| TabPFN | 0.619 (0.006) | 1.28 | 0.0895 | 0.078 | 48.2% | 0.617 |
| TabPFN, synthetic-only checkpoint | 0.615 (0.007) | 1.38 | 0.0896 | 0.079 | 50.7% | 0.609 |
| Correctly specified LR | 0.560 (0.009) | 0.06 | 0.1372 | 0.227 | 35.4% | 0.557 |
| **10%, n=250 (true-risk AUC 0.713)** | | | | | | |
| Logistic regression | 0.645 (0.007) | 1.28 | 0.0886 | 0.075 | 61.9% | 0.635 |
| Spline LR, fixed penalty | 0.586 (0.007) | 0.19 | 0.1009 | 0.133 | 42.7% | 0.560 |
| Random forest | 0.615 (0.009) | 0.51 | 0.0918 | 0.090 | 56.7% | 0.610 |
| Random forest, default settings | 0.622 (0.006) | 0.60 | 0.0887 | 0.076 | 57.6% | 0.605 |
| XGBoost | 0.583 (0.010) | 0.29 | 0.0952 | 0.108 | 35.1% | 0.568 |
| XGBoost, default settings | 0.580 (0.007) | 0.19 | 0.0989 | 0.126 | 26.4% | 0.568 |
| TabPFN | 0.647 (0.007) | 1.01 | 0.0877 | 0.069 | 42.3% | 0.644 |
| TabPFN, synthetic-only checkpoint | 0.647 (0.008) | 1.01 | 0.0877 | 0.069 | 41.7% | 0.642 |
| Correctly specified LR | 0.612 (0.008) | 0.26 | 0.0962 | 0.111 | 46.6% | 0.601 |
| **10%, n=500 (true-risk AUC 0.716)** | | | | | | |
| Logistic regression | 0.662 (0.003) | 1.22 | 0.0877 | 0.067 | 64.2% | 0.647 |
| Spline LR, fixed penalty | 0.604 (0.007) | 0.28 | 0.0954 | 0.110 | 48.0% | 0.587 |
| Random forest | 0.639 (0.008) | 0.82 | 0.0886 | 0.073 | 57.8% | 0.629 |
| Random forest, default settings | 0.634 (0.006) | 0.59 | 0.0887 | 0.074 | 57.5% | 0.623 |
| XGBoost | 0.599 (0.010) | 0.27 | 0.0952 | 0.108 | 41.7% | 0.596 |
| XGBoost, default settings | 0.593 (0.006) | 0.23 | 0.0979 | 0.122 | 32.0% | 0.587 |
| TabPFN | 0.667 (0.005) | 0.97 | 0.0870 | 0.061 | 43.7% | 0.663 |
| TabPFN, synthetic-only checkpoint | 0.669 (0.005) | 0.96 | 0.0870 | 0.060 | 43.7% | 0.661 |

| | | | | | | |
|---|---|---|---|---|---|---|
| Correctly specified LR | 0.638 (0.009) | 0.49 | 0.0906 | 0.085 | 51.4% | 0.633 |
| **10%, n=1,000 (true-risk AUC 0.712)** | | | | | | |
| Logistic regression | 0.675 (0.002) | 0.79 | 0.0864 | 0.056 | 61.9% | 0.666 |
| Spline LR, fixed penalty | 0.642 (0.003) | 0.46 | 0.0893 | 0.078 | 53.5% | 0.613 |
| Random forest | 0.660 (0.002) | 0.80 | 0.0870 | 0.062 | 59.8% | 0.645 |
| Random forest, default settings | 0.646 (0.003) | 0.64 | 0.0879 | 0.069 | 58.4% | 0.632 |
| XGBoost | 0.642 (0.004) | 0.68 | 0.0888 | 0.074 | 54.1% | 0.632 |
| XGBoost, default settings | 0.616 (0.004) | 0.34 | 0.0930 | 0.100 | 40.5% | 0.604 |
| TabPFN | 0.680 (0.002) | 0.88 | 0.0859 | 0.052 | 47.6% | 0.674 |
| TabPFN, synthetic-only checkpoint | 0.680 (0.002) | 0.87 | 0.0859 | 0.052 | 47.6% | 0.672 |
| Correctly specified LR | 0.673 (0.002) | 0.72 | 0.0864 | 0.056 | 56.6% | 0.663 |
| **10%, n=2,000 (true-risk AUC 0.707)** | | | | | | |
| Logistic regression | 0.684 (0.002) | 0.87 | 0.0858 | 0.045 | 61.9% | 0.679 |
| Spline LR, fixed penalty | 0.664 (0.002) | 0.67 | 0.0869 | 0.056 | 55.5% | 0.637 |
| Random forest | 0.666 (0.002) | 0.82 | 0.0870 | 0.057 | 60.2% | 0.648 |
| Random forest, default settings | 0.653 (0.002) | 0.66 | 0.0878 | 0.063 | 59.4% | 0.637 |
| XGBoost | 0.658 (0.003) | 0.77 | 0.0878 | 0.063 | 56.2% | 0.640 |
| XGBoost, default settings | 0.634 (0.003) | 0.45 | 0.0907 | 0.083 | 48.1% | 0.615 |
| TabPFN | 0.687 (0.002) | 0.89 | 0.0855 | 0.042 | 47.5% | 0.679 |
| TabPFN, synthetic-only checkpoint | 0.686 (0.002) | 0.89 | 0.0855 | 0.041 | 47.6% | 0.678 |
| Correctly specified LR | 0.688 (0.002) | 0.81 | 0.0853 | 0.039 | 57.9% | 0.677 |
| **10%, n=5,000 (true-risk AUC 0.714)** | | | | | | |
| Logistic regression | 0.690 (0.002) | 1.00 | 0.0853 | 0.046 | 63.7% | 0.682 |
| Spline LR, fixed penalty | 0.681 (0.002) | 0.88 | 0.0852 | 0.045 | 58.2% | 0.663 |
| Random forest | 0.673 (0.002) | 0.94 | 0.0863 | 0.056 | 60.6% | 0.659 |
| Random forest, default settings | 0.662 (0.002) | 0.77 | 0.0869 | 0.061 | 60.8% | 0.648 |
| XGBoost | 0.674 (0.002) | 0.97 | 0.0864 | 0.056 | 59.9% | 0.659 |
| XGBoost, default settings | 0.658 (0.002) | 0.69 | 0.0875 | 0.066 | 56.1% | 0.642 |
| TabPFN | 0.693 (0.002) | 0.98 | 0.0850 | 0.043 | 47.7% | 0.684 |
| TabPFN, synthetic-only checkpoint | 0.693 (0.002) | 0.99 | 0.0849 | 0.042 | 47.9% | 0.682 |
| Correctly specified LR | 0.697 (0.002) | 0.98 | 0.0842 | 0.033 | 60.4% | 0.684 |
| **10%, n=10,000 (true-risk AUC 0.712)** | | | | | | |
| Logistic regression | 0.689 (0.001) | 0.96 | 0.0851 | 0.039 | 59.5% | 0.672 |
| Spline LR, fixed penalty | 0.689 (0.001) | 0.94 | 0.0851 | 0.039 | 59.0% | 0.673 |
| Random forest | 0.681 (0.001) | 0.99 | 0.0863 | 0.052 | 61.1% | 0.667 |
| Random forest, default settings | 0.669 (0.001) | 0.82 | 0.0868 | 0.057 | 62.1% | 0.657 |
| XGBoost | 0.681 (0.001) | 1.00 | 0.0863 | 0.053 | 61.3% | 0.668 |
| XGBoost, default settings | 0.672 (0.001) | 0.82 | 0.0868 | 0.057 | 59.7% | 0.659 |
| TabPFN | 0.697 (0.001) | 0.96 | 0.0851 | 0.038 | 47.9% | 0.690 |

| | | | | | | |
|---|---|---|---|---|---|---|
| TabPFN, synthetic-only checkpoint | 0.696 (0.001) | 0.98 | 0.0850 | 0.038 | 47.5% | 0.688 |
| Correctly specified LR | 0.699 (0.001) | 0.98 | 0.0844 | 0.028 | 61.2% | 0.689 |
| **20%, n=100 (true-risk AUC 0.704)** | | | | | | |
| Logistic regression | 0.645 (0.006) | 1.21 | 0.1576 | 0.117 | 61.7% | 0.634 |
| Spline LR, fixed penalty | 0.572 (0.008) | 0.12 | 0.2032 | 0.243 | 44.4% | 0.570 |
| Random forest | 0.617 (0.006) | 0.68 | 0.1613 | 0.131 | 59.8% | 0.623 |
| Random forest, default settings | 0.628 (0.006) | 0.77 | 0.1564 | 0.114 | 61.4% | 0.626 |
| XGBoost | 0.583 (0.008) | 0.25 | 0.1809 | 0.191 | 42.7% | 0.587 |
| XGBoost, default settings | 0.580 (0.007) | 0.16 | 0.1901 | 0.216 | 35.7% | 0.586 |
| TabPFN | 0.631 (0.008) | 0.90 | 0.1558 | 0.109 | 52.2% | 0.637 |
| TabPFN, synthetic-only checkpoint | 0.631 (0.009) | 0.91 | 0.1556 | 0.108 | 51.6% | 0.635 |
| Correctly specified LR | 0.579 (0.010) | 0.12 | 0.1990 | 0.233 | 46.0% | 0.580 |
| **20%, n=250 (true-risk AUC 0.703)** | | | | | | |
| Logistic regression | 0.650 (0.002) | 1.14 | 0.1545 | 0.098 | 61.6% | 0.643 |
| Spline LR, fixed penalty | 0.600 (0.004) | 0.24 | 0.1739 | 0.170 | 49.9% | 0.591 |
| Random forest | 0.637 (0.004) | 0.93 | 0.1560 | 0.105 | 61.6% | 0.636 |
| Random forest, default settings | 0.632 (0.003) | 0.68 | 0.1559 | 0.105 | 59.8% | 0.628 |
| XGBoost | 0.601 (0.006) | 0.35 | 0.1716 | 0.157 | 46.8% | 0.602 |
| XGBoost, default settings | 0.590 (0.003) | 0.19 | 0.1814 | 0.190 | 38.0% | 0.589 |
| TabPFN | 0.652 (0.004) | 1.00 | 0.1539 | 0.094 | 50.1% | 0.650 |
| TabPFN, synthetic-only checkpoint | 0.652 (0.004) | 1.02 | 0.1539 | 0.094 | 49.0% | 0.649 |
| Correctly specified LR | 0.629 (0.005) | 0.42 | 0.1620 | 0.130 | 52.2% | 0.631 |
| **20%, n=500 (true-risk AUC 0.705)** | | | | | | |
| Logistic regression | 0.663 (0.002) | 0.93 | 0.1513 | 0.088 | 61.7% | 0.660 |
| Spline LR, fixed penalty | 0.628 (0.003) | 0.38 | 0.1603 | 0.129 | 54.5% | 0.617 |
| Random forest | 0.653 (0.002) | 0.97 | 0.1524 | 0.094 | 60.9% | 0.651 |
| Random forest, default settings | 0.644 (0.002) | 0.75 | 0.1536 | 0.100 | 60.0% | 0.639 |
| XGBoost | 0.627 (0.004) | 0.58 | 0.1603 | 0.127 | 53.8% | 0.625 |
| XGBoost, default settings | 0.610 (0.003) | 0.29 | 0.1698 | 0.163 | 43.9% | 0.603 |
| TabPFN | 0.669 (0.001) | 0.93 | 0.1499 | 0.080 | 51.7% | 0.670 |
| TabPFN, synthetic-only checkpoint | 0.669 (0.001) | 0.94 | 0.1498 | 0.080 | 51.6% | 0.668 |
| Correctly specified LR | 0.661 (0.003) | 0.63 | 0.1526 | 0.094 | 56.6% | 0.662 |
| **20%, n=1,000 (true-risk AUC 0.706)** | | | | | | |
| Logistic regression | 0.672 (0.002) | 0.87 | 0.1504 | 0.078 | 61.6% | 0.672 |
| Spline LR, fixed penalty | 0.652 (0.002) | 0.57 | 0.1537 | 0.098 | 56.7% | 0.639 |
| Random forest | 0.661 (0.002) | 0.92 | 0.1520 | 0.088 | 61.3% | 0.656 |
| Random forest, default settings | 0.651 (0.002) | 0.75 | 0.1534 | 0.096 | 60.7% | 0.647 |
| XGBoost | 0.649 (0.002) | 0.82 | 0.1542 | 0.100 | 58.4% | 0.643 |
| XGBoost, default settings | 0.626 (0.002) | 0.41 | 0.1621 | 0.134 | 50.0% | 0.619 |

| | | | | | | |
|---|---|---|---|---|---|---|
| TabPFN | 0.676 (0.002) | 0.87 | 0.1495 | 0.071 | 53.2% | 0.678 |
| TabPFN, synthetic-only checkpoint | 0.675 (0.002) | 0.86 | 0.1496 | 0.072 | 52.8% | 0.675 |
| Correctly specified LR | 0.676 (0.002) | 0.77 | 0.1496 | 0.073 | 58.4% | 0.673 |
| **20%, n=2,000 (true-risk AUC 0.707)** | | | | | | |
| Logistic regression | 0.677 (0.002) | 0.95 | 0.1491 | 0.071 | 62.9% | 0.681 |
| Spline LR, fixed penalty | 0.665 (0.002) | 0.78 | 0.1506 | 0.081 | 57.4% | 0.661 |
| Random forest | 0.662 (0.002) | 0.93 | 0.1513 | 0.086 | 59.1% | 0.659 |
| Random forest, default settings | 0.654 (0.002) | 0.78 | 0.1524 | 0.093 | 60.5% | 0.651 |
| XGBoost | 0.658 (0.002) | 0.85 | 0.1522 | 0.091 | 58.3% | 0.652 |
| XGBoost, default settings | 0.639 (0.002) | 0.56 | 0.1568 | 0.114 | 54.6% | 0.636 |
| TabPFN | 0.680 (0.002) | 0.93 | 0.1487 | 0.067 | 52.2% | 0.684 |
| TabPFN, synthetic-only checkpoint | 0.679 (0.002) | 0.92 | 0.1488 | 0.068 | 51.8% | 0.682 |
| Correctly specified LR | 0.683 (0.002) | 0.90 | 0.1478 | 0.061 | 59.7% | 0.684 |
| **20%, n=5,000 (true-risk AUC 0.709)** | | | | | | |
| Logistic regression | 0.678 (0.002) | 0.92 | 0.1487 | 0.068 | 58.7% | 0.667 |
| Spline LR, fixed penalty | 0.678 (0.002) | 0.90 | 0.1486 | 0.068 | 58.3% | 0.668 |
| Random forest | 0.670 (0.002) | 0.98 | 0.1504 | 0.081 | 59.9% | 0.666 |
| Random forest, default settings | 0.662 (0.002) | 0.84 | 0.1514 | 0.087 | 61.4% | 0.657 |
| XGBoost | 0.671 (0.002) | 0.97 | 0.1505 | 0.082 | 59.8% | 0.663 |
| XGBoost, default settings | 0.659 (0.002) | 0.76 | 0.1522 | 0.092 | 58.5% | 0.652 |
| TabPFN | 0.687 (0.002) | 0.92 | 0.1477 | 0.061 | 52.8% | 0.686 |
| TabPFN, synthetic-only checkpoint | 0.687 (0.002) | 0.93 | 0.1477 | 0.061 | 52.7% | 0.685 |
| Correctly specified LR | 0.689 (0.002) | 0.95 | 0.1468 | 0.052 | 60.8% | 0.687 |
| **20%, n=10,000 (true-risk AUC 0.707)** | | | | | | |
| Logistic regression | 0.684 (0.001) | 0.99 | 0.1470 | 0.058 | 59.1% | 0.675 |
| Spline LR, fixed penalty | 0.684 (0.001) | 0.98 | 0.1470 | 0.058 | 58.8% | 0.675 |
| Random forest | 0.674 (0.001) | 1.02 | 0.1492 | 0.074 | 60.3% | 0.669 |
| Random forest, default settings | 0.666 (0.001) | 0.89 | 0.1500 | 0.080 | 61.8% | 0.660 |
| XGBoost | 0.675 (0.001) | 1.06 | 0.1492 | 0.074 | 60.8% | 0.670 |
| XGBoost, default settings | 0.670 (0.001) | 0.88 | 0.1497 | 0.078 | 60.4% | 0.663 |
| TabPFN | 0.690 (0.001) | 0.96 | 0.1466 | 0.054 | 52.3% | 0.688 |
| TabPFN, synthetic-only checkpoint | 0.690 (0.001) | 0.97 | 0.1465 | 0.054 | 52.1% | 0.687 |
| Correctly specified LR | 0.692 (0.001) | 1.02 | 0.1457 | 0.044 | 61.2% | 0.689 |

Means over 20 replicates (median for the calibration slope). Sens., sensitivity at a cut-off equal to the training event rate. AUC real, AUC on the real Cohort B evaluation set. MCSE, Monte Carlo standard error. Correctly specified LR: unpenalised logistic regression with the exact terms of the data-generating model (upper reference, not a realistic comparator).

**Supplementary Table S16** Simulation: paired AUC differences of TabPFN against the best comparator and the correctly specified logistic regression

| Prevalence | Training n | Best comparator | TabPFN − best (MCSE) | TabPFN higher | TabPFN − correct LR (MCSE) | TabPFN higher |
| --- | --- | --- | --- | --- | --- | --- |
| 5% | 100 | Logistic regression | −0.014 (0.007) | 25% | +0.111 (0.006) | 100% |
| 5% | 250 | Logistic regression | −0.004 (0.006) | 60% | +0.049 (0.007) | 90% |
| 5% | 500 | Logistic regression | +0.005 (0.003) | 60% | +0.035 (0.005) | 95% |
| 5% | 1,000 | Logistic regression | +0.008 (0.001) | 100% | +0.023 (0.004) | 90% |
| 5% | 2,000 | Logistic regression | +0.003 (0.001) | 75% | +0.004 (0.002) | 60% |
| 5% | 5,000 | Logistic regression | +0.003 (0.001) | 85% | −0.002 (0.001) | 45% |
| 5% | 10,000 | Logistic regression | +0.004 (0.001) | 90% | −0.004 (0.001) | 5% |
| 10% | 100 | Logistic regression | −0.031 (0.006) | 5% | +0.059 (0.008) | 100% |
| 10% | 250 | Logistic regression | +0.002 (0.004) | 60% | +0.035 (0.006) | 90% |
| 10% | 500 | Logistic regression | +0.005 (0.002) | 80% | +0.029 (0.004) | 95% |
| 10% | 1,000 | Logistic regression | +0.005 (0.001) | 80% | +0.007 (0.002) | 75% |
| 10% | 2,000 | Logistic regression | +0.002 (0.001) | 80% | −0.001 (0.002) | 30% |
| 10% | 5,000 | Logistic regression | +0.003 (0.001) | 100% | −0.004 (0.001) | 0% |
| 10% | 10,000 | Logistic regression | +0.007 (0.001) | 100% | −0.003 (0.000) | 0% |
| 20% | 100 | Logistic regression | −0.014 (0.009) | 40% | +0.051 (0.005) | 100% |
| 20% | 250 | Logistic regression | +0.002 (0.004) | 70% | +0.022 (0.004) | 95% |
| 20% | 500 | Logistic regression | +0.007 (0.001) | 90% | +0.008 (0.003) | 70% |
| 20% | 1,000 | Logistic regression | +0.004 (0.001) | 90% | +0.001 (0.001) | 50% |
| 20% | 2,000 | Logistic regression | +0.003 (0.001) | 80% | −0.003 (0.001) | 20% |
| 20% | 5,000 | Spline LR, fixed penalty | +0.009 (0.001) | 100% | −0.003 (0.000) | 5% |
| 20% | 10,000 | Logistic regression | +0.006 (0.000) | 100% | −0.002 (0.000) | 0% |

Mean paired difference over 20 replicates with Monte Carlo standard error; proportion of replicates in which TabPFN had the higher AUC. Best comparator chosen post hoc per scenario among the primary and sensitivity specifications (excluding the correctly specified LR).

#### **Supplementary Table S17** Second simulation: threshold effects, heavy tails and covariate shift (prevalence 10%)

| Model | AUC (MCSE) | Slope | Intercept | rMSPE |
| --- | --- | --- | --- | --- |
| **In-distribution test set, n=100 (true-risk AUC 0.761; TabPFN − best −0.021, MCSE 0.006)** | | | | |
| Logistic regression | 0.646 (0.009) | 0.97 | −0.05 | 0.107 |
| Spline LR, fixed penalty | 0.586 (0.010) | 0.10 | −0.20 | 0.194 |
| Random forest | 0.654 (0.011) | 0.57 | −0.12 | 0.099 |
| Random forest, default settings | 0.675 (0.006) | 0.85 | −0.03 | 0.084 |
| XGBoost | 0.611 (0.013) | 0.28 | +0.27 | 0.136 |
| XGBoost, default settings | 0.629 (0.007) | 0.25 | +0.36 | 0.146 |
| TabPFN | 0.654 (0.006) | 0.60 | −0.02 | 0.100 |
| TabPFN, synthetic-only checkpoint | 0.648 (0.007) | 0.63 | −0.03 | 0.102 |
| **In-distribution test set, n=250 (true-risk AUC 0.759; TabPFN − best −0.005, MCSE 0.003)** | | | | |

| | | | | |
|---|---|---|---|---|
| Logistic regression | 0.676 (0.003) | 1.11 | −0.07 | 0.085 |
| Spline LR, fixed penalty | 0.616 (0.005) | 0.17 | −0.18 | 0.159 |
| Random forest | 0.684 (0.004) | 0.66 | −0.10 | 0.091 |
| Random forest, default settings | 0.689 (0.004) | 0.74 | −0.08 | 0.083 |
| XGBoost | 0.663 (0.005) | 0.47 | +0.17 | 0.112 |
| XGBoost, default settings | 0.648 (0.004) | 0.29 | +0.51 | 0.135 |
| TabPFN | 0.684 (0.003) | 0.79 | +0.08 | 0.084 |
| TabPFN, synthetic-only checkpoint | 0.680 (0.003) | 0.81 | +0.08 | 0.086 |
| **In-distribution test set, n=500 (true-risk AUC 0.760; TabPFN − best +0.003, MCSE 0.003)** | | | | |
| Logistic regression | 0.682 (0.002) | 0.99 | +0.01 | 0.078 |
| Spline LR, fixed penalty | 0.649 (0.005) | 0.28 | +0.03 | 0.119 |
| Random forest | 0.694 (0.005) | 0.90 | −0.02 | 0.077 |
| Random forest, default settings | 0.695 (0.003) | 0.70 | −0.00 | 0.074 |
| XGBoost | 0.681 (0.006) | 0.67 | +0.07 | 0.088 |
| XGBoost, default settings | 0.654 (0.005) | 0.34 | +0.46 | 0.117 |
| TabPFN | 0.697 (0.002) | 0.84 | +0.22 | 0.076 |
| TabPFN, synthetic-only checkpoint | 0.693 (0.002) | 0.84 | +0.21 | 0.077 |
| **In-distribution test set, n=1,000 (true-risk AUC 0.759; TabPFN − best +0.001, MCSE 0.002)** | | | | |
| Logistic regression | 0.682 (0.003) | 0.93 | −0.01 | 0.075 |
| Spline LR, fixed penalty | 0.673 (0.004) | 0.47 | −0.00 | 0.094 |
| Random forest | 0.702 (0.003) | 0.95 | −0.02 | 0.071 |
| Random forest, default settings | 0.699 (0.003) | 0.75 | −0.05 | 0.071 |
| XGBoost | 0.699 (0.003) | 0.80 | −0.01 | 0.074 |
| XGBoost, default settings | 0.664 (0.004) | 0.43 | +0.17 | 0.104 |
| TabPFN | 0.703 (0.002) | 0.87 | +0.21 | 0.071 |
| TabPFN, synthetic-only checkpoint | 0.698 (0.003) | 0.86 | +0.20 | 0.072 |
| **In-distribution test set, n=2,000 (true-risk AUC 0.761; TabPFN − best +0.001, MCSE 0.001)** | | | | |
| Logistic regression | 0.699 (0.002) | 0.97 | −0.02 | 0.069 |
| Spline LR, fixed penalty | 0.706 (0.001) | 0.71 | −0.02 | 0.074 |
| Random forest | 0.718 (0.002) | 1.02 | −0.03 | 0.062 |
| Random forest, default settings | 0.712 (0.002) | 0.83 | −0.06 | 0.066 |
| XGBoost | 0.716 (0.002) | 0.96 | −0.02 | 0.063 |
| XGBoost, default settings | 0.690 (0.002) | 0.59 | +0.06 | 0.085 |
| TabPFN | 0.719 (0.002) | 0.99 | +0.22 | 0.063 |
| TabPFN, synthetic-only checkpoint | 0.717 (0.002) | 0.97 | +0.20 | 0.064 |
| **In-distribution test set, n=5,000 (true-risk AUC 0.759; TabPFN − best −0.001, MCSE 0.001)** | | | | |
| Logistic regression | 0.699 (0.001) | 0.97 | −0.01 | 0.068 |
| Spline LR, fixed penalty | 0.714 (0.001) | 0.87 | −0.00 | 0.063 |
| Random forest | 0.719 (0.001) | 1.01 | −0.00 | 0.060 |

| | | | | |
|---|---|---|---|---|
| Random forest, default settings | 0.712 (0.001) | 0.85 | −0.03 | 0.064 |
| XGBoost | 0.722 (0.001) | 1.00 | −0.00 | 0.058 |
| XGBoost, default settings | 0.706 (0.001) | 0.76 | +0.02 | 0.071 |
| TabPFN | 0.721 (0.001) | 0.97 | +0.23 | 0.061 |
| TabPFN, synthetic-only checkpoint | 0.719 (0.001) | 0.98 | +0.22 | 0.062 |
| **In-distribution test set, n=10,000 (true-risk AUC 0.757; TabPFN − best −0.001, MCSE 0.001)** | | | | |
| Logistic regression | 0.723 (0.001) | 0.92 | −0.00 | 0.056 |
| Spline LR, fixed penalty | 0.723 (0.001) | 0.91 | −0.00 | 0.056 |
| Random forest | 0.725 (0.001) | 1.02 | −0.00 | 0.056 |
| Random forest, default settings | 0.718 (0.001) | 0.85 | −0.03 | 0.060 |
| XGBoost | 0.730 (0.001) | 1.05 | +0.00 | 0.052 |
| XGBoost, default settings | 0.723 (0.001) | 0.85 | +0.01 | 0.059 |
| TabPFN | 0.728 (0.001) | 0.92 | +0.23 | 0.056 |
| TabPFN, synthetic-only checkpoint | 0.727 (0.001) | 0.94 | +0.22 | 0.056 |
| **Shifted test set, n=100 (true-risk AUC 0.749; TabPFN − best −0.022, MCSE 0.006)** | | | | |
| Logistic regression | 0.641 (0.008) | 1.02 | +0.03 | 0.129 |
| Spline LR, fixed penalty | 0.582 (0.009) | 0.09 | −0.30 | 0.224 |
| Random forest | 0.642 (0.011) | 0.47 | +0.10 | 0.117 |
| Random forest, default settings | 0.662 (0.007) | 0.92 | +0.06 | 0.101 |
| XGBoost | 0.604 (0.013) | 0.24 | +0.26 | 0.164 |
| XGBoost, default settings | 0.618 (0.008) | 0.23 | +0.40 | 0.177 |
| TabPFN | 0.641 (0.006) | 0.51 | +0.10 | 0.122 |
| TabPFN, synthetic-only checkpoint | 0.637 (0.006) | 0.54 | +0.13 | 0.124 |
| **Shifted test set, n=250 (true-risk AUC 0.752; TabPFN − best −0.005, MCSE 0.003)** | | | | |
| Logistic regression | 0.669 (0.004) | 1.06 | −0.07 | 0.099 |
| Spline LR, fixed penalty | 0.607 (0.005) | 0.16 | −0.25 | 0.185 |
| Random forest | 0.670 (0.003) | 0.65 | −0.16 | 0.108 |
| Random forest, default settings | 0.674 (0.004) | 0.72 | −0.19 | 0.101 |
| XGBoost | 0.650 (0.006) | 0.41 | +0.08 | 0.134 |
| XGBoost, default settings | 0.633 (0.004) | 0.24 | +0.35 | 0.161 |
| TabPFN | 0.669 (0.004) | 0.72 | +0.04 | 0.101 |
| TabPFN, synthetic-only checkpoint | 0.666 (0.005) | 0.73 | +0.05 | 0.103 |
| **Shifted test set, n=500 (true-risk AUC 0.749; TabPFN − best +0.003, MCSE 0.003)** | | | | |
| Logistic regression | 0.673 (0.002) | 0.93 | +0.23 | 0.100 |
| Spline LR, fixed penalty | 0.635 (0.006) | 0.24 | +0.14 | 0.141 |
| Random forest | 0.679 (0.005) | 0.88 | +0.18 | 0.097 |
| Random forest, default settings | 0.680 (0.003) | 0.72 | +0.14 | 0.094 |
| XGBoost | 0.668 (0.006) | 0.62 | +0.26 | 0.111 |

| | | | | |
|---|---|---|---|---|
| XGBoost, default settings | 0.639 (0.005) | 0.32 | +0.55 | 0.146 |
| TabPFN | 0.683 (0.002) | 0.84 | +0.37 | 0.099 |
| TabPFN, synthetic-only checkpoint | 0.680 (0.002) | 0.81 | +0.37 | 0.101 |
| **Shifted test set, n=1,000 (true-risk AUC 0.752; TabPFN − best +0.003, MCSE 0.002)** | | | | |
| Logistic regression | 0.679 (0.002) | 0.91 | +0.17 | 0.102 |
| Spline LR, fixed penalty | 0.664 (0.003) | 0.44 | +0.10 | 0.118 |
| Random forest | 0.690 (0.002) | 0.95 | +0.07 | 0.096 |
| Random forest, default settings | 0.685 (0.003) | 0.77 | +0.05 | 0.096 |
| XGBoost | 0.686 (0.003) | 0.75 | +0.10 | 0.100 |
| XGBoost, default settings | 0.651 (0.004) | 0.39 | +0.30 | 0.134 |
| TabPFN | 0.692 (0.002) | 0.88 | +0.32 | 0.097 |
| TabPFN, synthetic-only checkpoint | 0.689 (0.002) | 0.86 | +0.30 | 0.099 |
| **Shifted test set, n=2,000 (true-risk AUC 0.749; TabPFN − best +0.002, MCSE 0.001)** | | | | |
| Logistic regression | 0.688 (0.002) | 0.92 | −0.02 | 0.086 |
| Spline LR, fixed penalty | 0.691 (0.002) | 0.69 | −0.06 | 0.091 |
| Random forest | 0.702 (0.002) | 1.04 | −0.04 | 0.079 |
| Random forest, default settings | 0.695 (0.002) | 0.84 | −0.07 | 0.083 |
| XGBoost | 0.700 (0.002) | 0.89 | −0.06 | 0.081 |
| XGBoost, default settings | 0.675 (0.002) | 0.55 | +0.02 | 0.106 |
| TabPFN | 0.703 (0.002) | 0.96 | +0.16 | 0.078 |
| TabPFN, synthetic-only checkpoint | 0.701 (0.002) | 0.96 | +0.16 | 0.079 |
| **Shifted test set, n=5,000 (true-risk AUC 0.752; TabPFN − best −0.002, MCSE 0.001)** | | | | |
| Logistic regression | 0.695 (0.002) | 0.95 | −0.04 | 0.084 |
| Spline LR, fixed penalty | 0.704 (0.001) | 0.87 | −0.09 | 0.080 |
| Random forest | 0.707 (0.001) | 1.03 | −0.08 | 0.078 |
| Random forest, default settings | 0.701 (0.001) | 0.87 | −0.11 | 0.083 |
| XGBoost | 0.711 (0.001) | 0.97 | −0.07 | 0.076 |
| XGBoost, default settings | 0.695 (0.001) | 0.72 | −0.07 | 0.090 |
| TabPFN | 0.710 (0.001) | 0.97 | +0.13 | 0.077 |
| TabPFN, synthetic-only checkpoint | 0.708 (0.001) | 0.97 | +0.13 | 0.078 |
| **Shifted test set, n=10,000 (true-risk AUC 0.749; TabPFN − best −0.001, MCSE 0.001)** | | | | |
| Logistic regression | 0.713 (0.002) | 0.96 | +0.01 | 0.074 |
| Spline LR, fixed penalty | 0.713 (0.002) | 0.95 | +0.01 | 0.074 |
| Random forest | 0.714 (0.001) | 1.02 | +0.04 | 0.073 |
| Random forest, default settings | 0.708 (0.002) | 0.88 | −0.00 | 0.078 |
| XGBoost | 0.719 (0.001) | 1.06 | +0.04 | 0.070 |
| XGBoost, default settings | 0.713 (0.001) | 0.85 | +0.02 | 0.077 |
| TabPFN | 0.718 (0.002) | 0.94 | +0.24 | 0.073 |

| | | | | |
|---|---|---|---|---|
| TabPFN, synthetic-only checkpoint | 0.717 (0.001) | 0.94 | +0.25 | 0.074 |

Means over 20 replicates (medians for calibration slope and intercept). Shifted test set: latent age, creatinine and BUN +0.5 SD, new site effects, intercept of the training population.

### Supplementary Figures

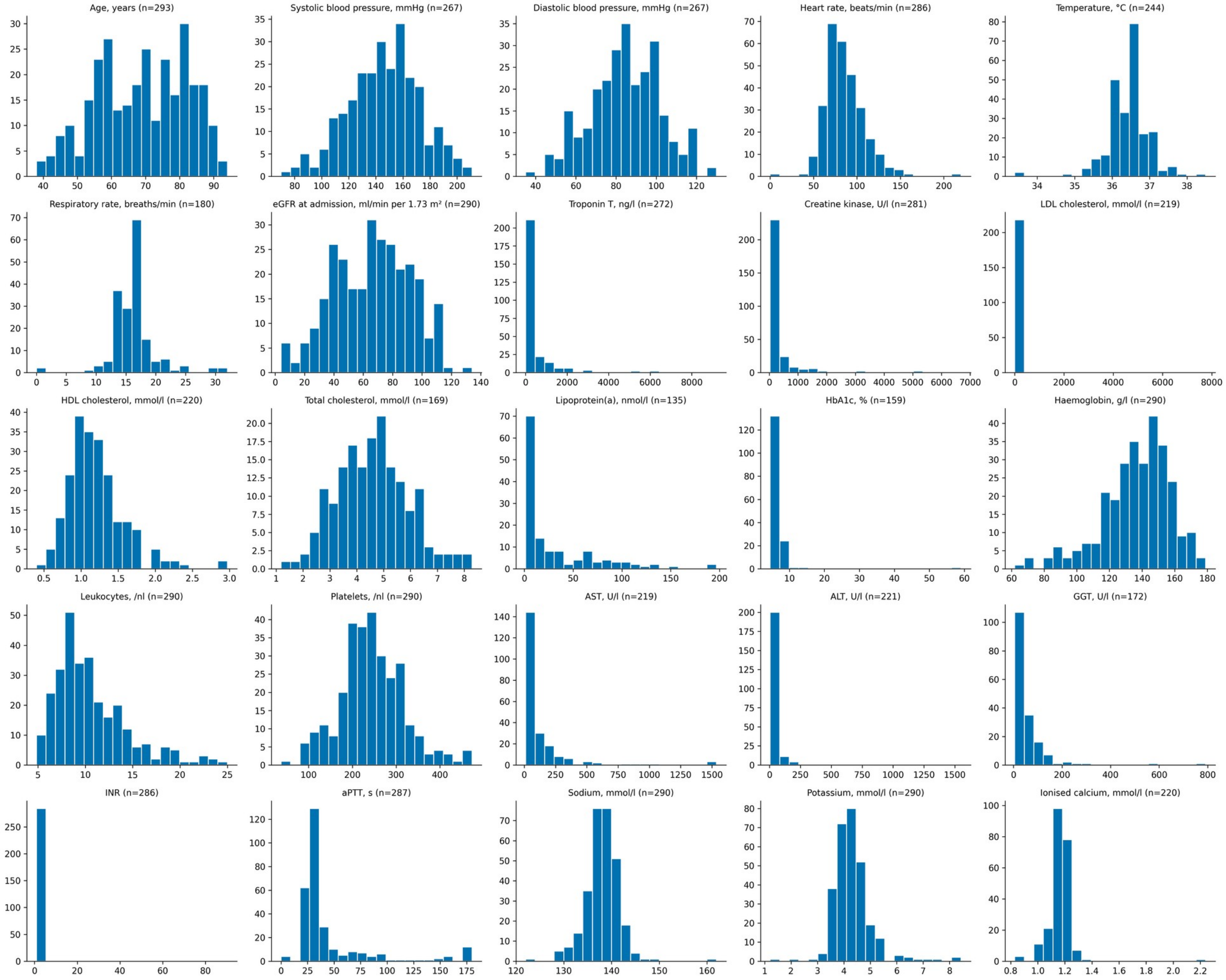

**Supplementary Figure S1** Cohort A: histograms of the continuous admission variables (number of non-missing values in the titles), used for the visual assessment of distributions.

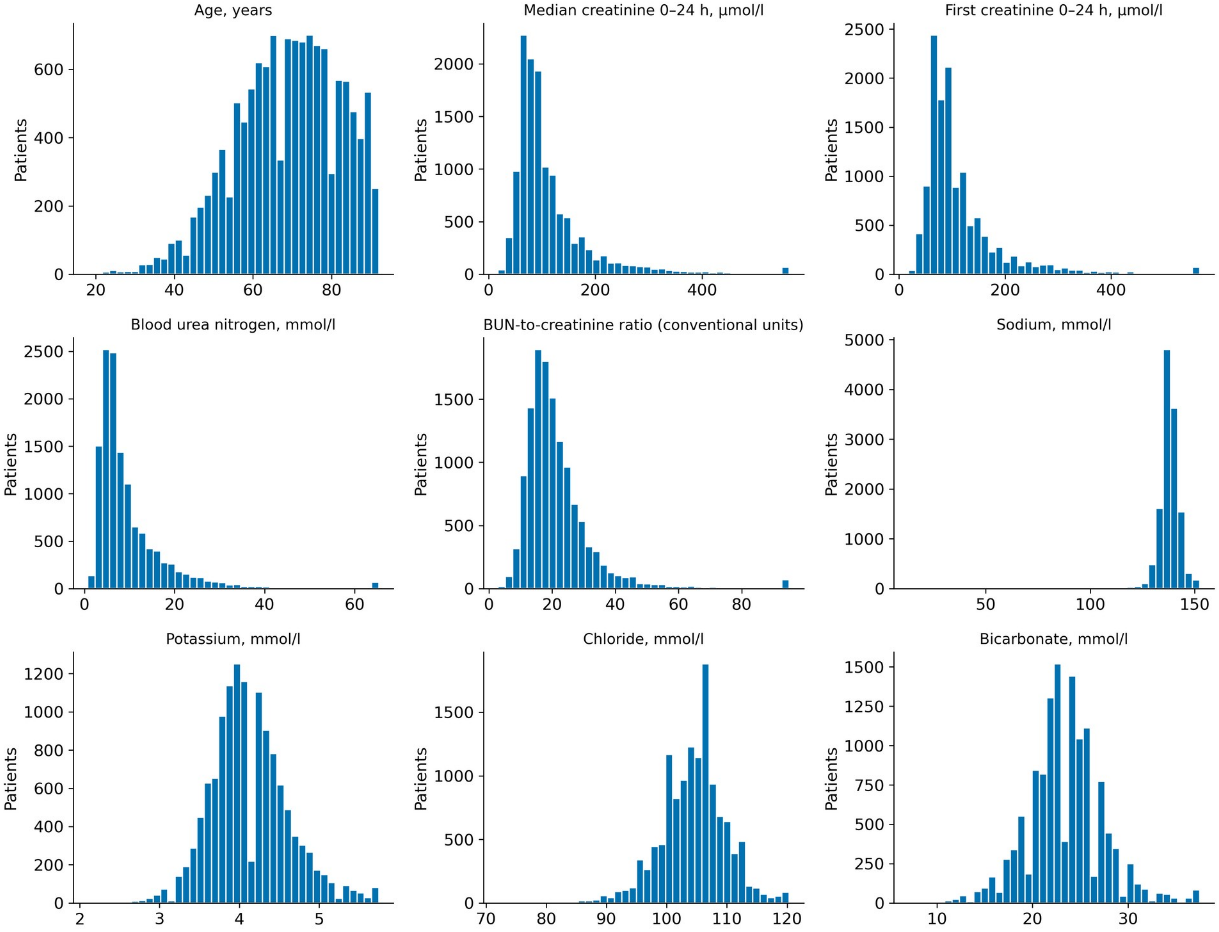

**Supplementary Figure S2** Cohort B: histograms of the continuous predictors (all four databases; values above the 99.5th percentile truncated for display). Sodium, chloride and bicarbonate were approximately symmetric and are summarised as mean ± SD.

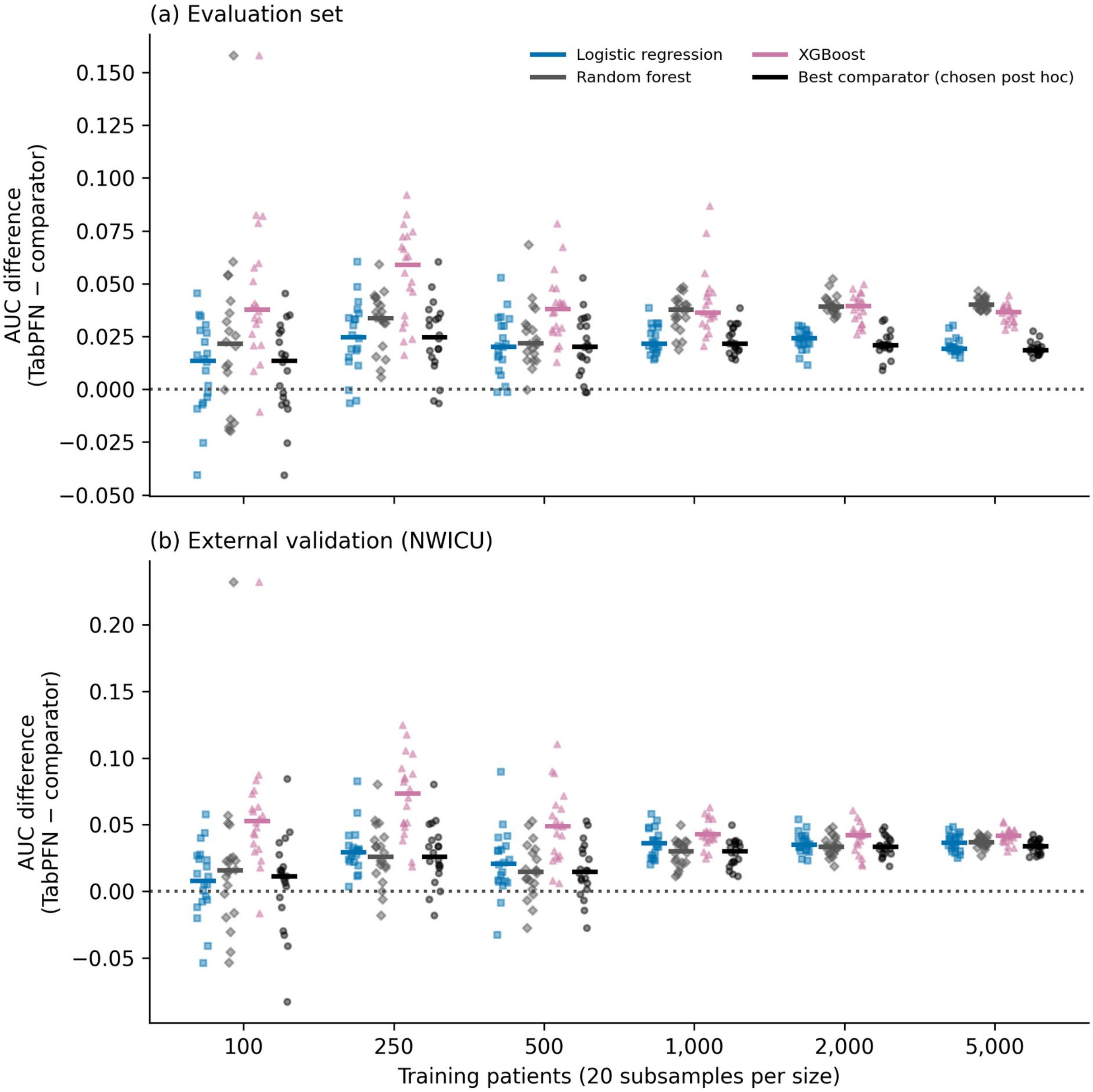

**Supplementary Figure S3** Cohort B: paired AUC differences (TabPFN minus comparator) in the 20 subsamples per training-set size on (a) the evaluation set and (b) NWICU. Points show individual subsamples, horizontal lines the medians; the dotted line marks no difference. The best comparator was chosen post hoc at each size (highest mean AUC among all comparator specifications).

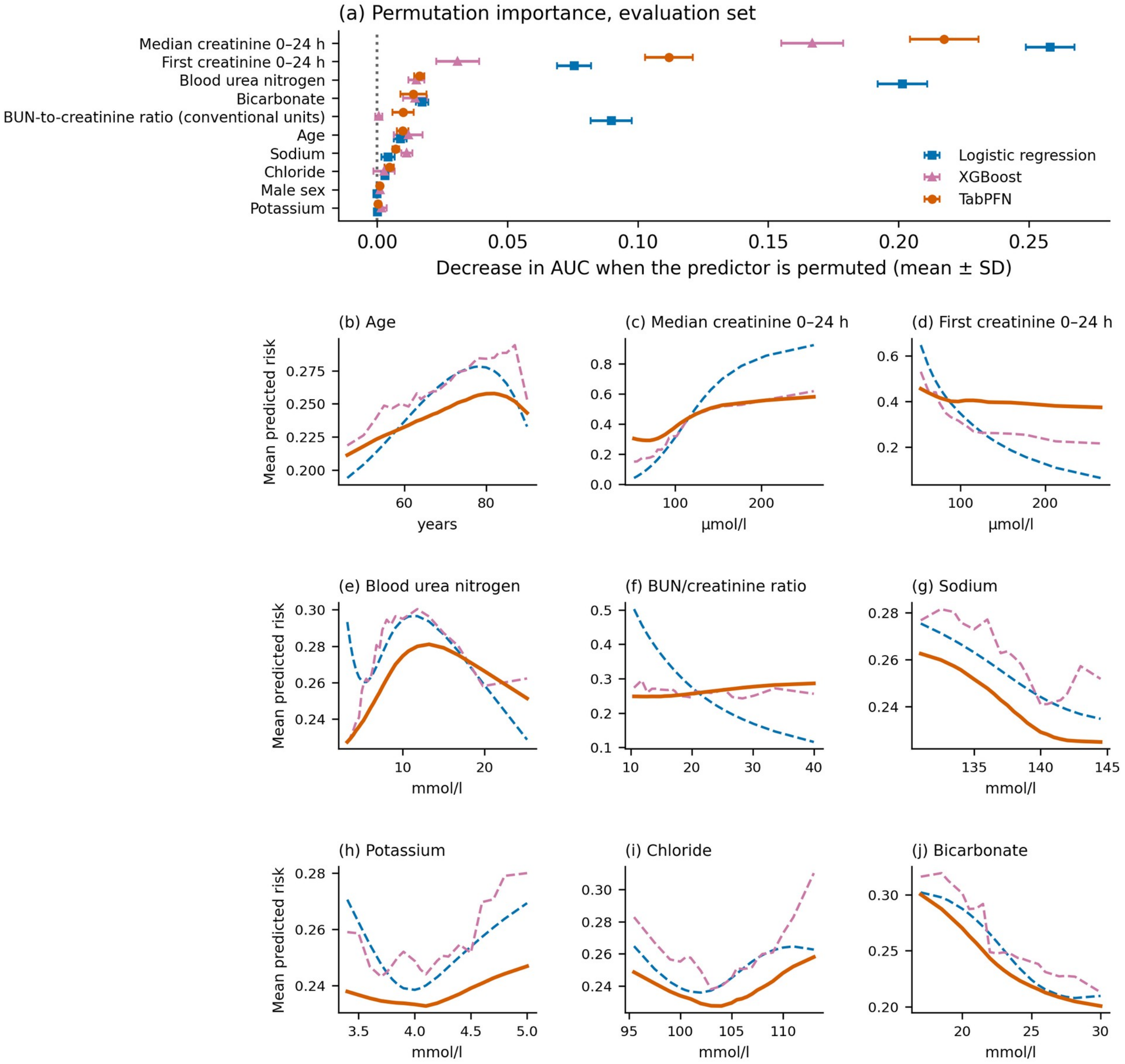

**Supplementary Figure S4** Global explanations for penalised logistic regression, tuned XGBoost and TabPFN trained on the full Cohort B training set. (a) Permutation importance on the evaluation set (decrease in AUC, mean ± SD of 10 permutations). (b–i) Partial dependence: mean predicted risk of 500 evaluation patients when one predictor is set to values between its 5th and 95th percentiles (creatinine in µmol/L, BUN in mmol/L). TabPFN solid line, comparators dashed.
